# A national platform for postoperative morbidity and mortality risk estimation

**DOI:** 10.64898/2026.12.21.26371151

**Authors:** Mathias Roesler, Cameron Wells, Luke Boyle, Malek Connor, Ian Bissett, Doug Campbell, Greg O’Grady, Chris Varghese

**Author notes:** **Corresponding author** Dr Chris Varghese, MBChB, BmedSc (Hons), Department of Surgery, University of Auckland, Auckland, New Zealand.

## Abstract

**Background:** Preoperative risk stratification is an integral component of perioperative care. We introduce Aotearoa’s Smart SUrgical Risk Estimator (ASSURE) to provide a machine-learning-based national postoperative risk-estimation platform.

**Methods:** Patients undergoing surgery were identified in the New Zealand National Minimum Dataset (January 2010-December 2024). Eleven routinely available preoperative predictors were used to train histogram-gradient-boosted and ordinal-binning gradient-boosted models. Discrimination and calibration were assessed using area under the receiver operating characteristic curve (AUROC), integrated calibration index (ICI), mean absolute error (MAE), continuous ranked probability scores (CRPS), area under the marginal calibration curve (MCA), and probability integral transform (PIT) histogram α scores.

**Results:** The training, calibration, and test cohorts comprised 2,239,441, 177,395, and 168,750 patients, respectively. At geographic cross-validation, models demonstrated excellent discrimination (AUROC 0.70–0.95) and calibration (ICI ≤ 1.40%) across all outcomes. In temporal external validation, strong discrimination was maintained for mortality (AUROC 0.92–0.95), specific complications (AUROC 0.74–0.94), with moderate performance for readmission (AUROC 0.68–0.69). Calibration was excellent across the clinically relevant probability range (ICI ≤ 0.40%). Discrete outcomes showed good accuracy (MAE of 3.9 days and CRPS of 2.95 days) and calibration (MCA of 0.89 and PIT α of 0.06). Fairness analyses demonstrated minimal performance bias across ethnicity, sex, surgical acuity, and age groups.

**Conclusions:** ASSURE is a nationally validated machine learning platform that predicts 24 postoperative outcomes from 11 preoperative inputs. The model is freely accessible at app.assure.cloud.edu.au and supports individualised perioperative risk stratification.

## Introduction

Perioperative prognostic models offer valuable data for personalised surgical care and are widely used for patient counselling and shared decision-making.^1,2^ Predictive models are, however, often limited by derivation in cohorts disparate from their intended use, lack of temporal and geographic validation, and their reliance on impractical inputs that are not readily accessible at the point of use.^3^ To overcome these limitations in the New Zealand population, a pragmatic risk-calculator (nzRISK) was developed in a national cohort of patients undergoing non-cardiac surgery to predict 30-day, 1-year and 2-year mortality.^4^

However, mortality represents only one dimension of perioperative risk. Postoperative complications are considerably more common and may have substantial consequences for patient recovery, long-term health and healthcare utilisation.^5,6^ Currently, few validated models exist to characterise complication risk, with the exception of specialty-specific models for single complications and the American College of Surgeons National Surgical Quality Improvement Program Surgical Risk Calculator. ^7–9^ Hence, comprehensive perioperative risk stratification remains challenging, with a paucity of available tools to quantify risk across the breadth of morbidity and mortality outcomes that can occur after surgery across different surgical contexts.

In addition to postoperative complications and mortality, outcomes such as days alive and out of hospital (DAOH) or length of postoperative stay (LOS_0_) offer insight into the recovery journey of a patient. DAOH is a patient-centred outcome that counts the number of days a patient spends alive and at home over a given temporal horizon.^10^ DAOH has been used in retrospective studies to measure the quality of patient care and equity.^11–13^ Similarly, LOS_0_ is a useful marker of inpatient resource utilization, and can guide perioperative planning. However, these outcomes have historically been challenging to predict accurately owing to their skewed and non-linear nature.^14^ Our group recently developed a novel binning-based machine learning (ML) strategy to achieve clinically robust performance,^15^ justifying its inclusion in this national perioperative risk prediction platform.

Here we introduce Aotearoa’s Smart SUrgical Risk Estimator (ASSURE), which leverages ML methods in an updated national cohort of 2.58 million patients undergoing surgery to predict 24 postoperative morbidity, mortality, and healthcare utilisation outcomes. ASSURE represents a scalable platform for surgical risk stratification that can be used by healthcare professionals. In this study, we perform comprehensive geographic cross-validation, temporal validation, bias and fairness evaluation and deploy the ASSURE risk estimator in a user-friendly web interface with downloadable reports.

## Methods

This study described predictive models for postoperative outcomes using ML and is reported in accordance with TRIPOD+AI guidelines,^16^ and was approved by the Auckland Health Research Ethics Committee (AH29056). Reporting also follows the latest recommendations for predictive modelling.^17^

### Data

The cohort comprised a national, population-based retrospective sample of 2,585,586 adults undergoing surgery under general or neuraxial anaesthesia in public hospitals in Aotearoa New Zealand between 1 January 2010 and 31 December 2024. Anonymisied, patient-level data came from the New Zealand Ministry of Health National Minimum Dataset and the New Zealand Cancer Registry, with mortality data confirmed via the National Health Index data set, which is linked to the New Zealand Register of Births, Deaths, and Marriages. All deaths in Aotearoa New Zealand are reported to this register with complete follow-up excluding those who died overseas. Procedures were coded based on Australian Classification of Health Interventions (ACHI) codes, a part of the International Classification of Diseases (ICD)-10-AM/ACHI/ACS classification system.

The data was split into three separate datasets based on the operation year. This allowed for a temporal testing of the models. The training set comprised all patients operated between the years 2010 and 2022 (87.6% of the full dataset). The data from patients operated in 2023 was used to recalibrate the binary outcome probabilities (6.8% of the full dataset). Finally, the 2024 data was used as the held-out test set used for final model performance evaluation (6.6% of the full dataset).

### Eligibility criteria

All adult patients aged ≥18 years undergoing surgery at a hospital in Aotearoa New Zealand with surgical procedure and general or neuraxial anaesthetic codes on the same date were included. For patients with multiple eligible procedures during the study period, only their first procedure was included.

If more than one eligible procedure occurred on the same day, we analysed the one with the highest Johns Hopkins severity classification.^4^ Patients could contribute procedures from multiple hospital admissions, but only the first procedure from each admission was included. If eligible procedures occurred within 90 days, only the first was retained to distinguish index operations from subsequent procedures related to complications. Patients were excluded from the study if they were domiciled outside of Aotearoa, New Zealand or if their ASA score was 6.

### Predictors

Inputs to ASSURE included age at admission (as an integer value), sex (categorized as female or male), self-reported ethnicity (priority coded as Māori, Pacific Peoples, Asian, European, or Middle Eastern, Latin American, African/Other (MELAA)), prior history of cancer, admission acuity (elective or acute), admission type (routine or transfer), trauma (yes or no), the American Society of Anesthesiologists (ASA) classification score,^4^ surgical specialty, subspecialty, and operative severity per the Johns Hopkins five-category classification system.^18^ A searchable list of procedures based on ICD code descriptors was generated to automatically map the input procedure to the relevant specialty, subspecialty, and operative severity score.

### Outcomes

#### Binary outcomes

Binary target outcomes for prediction included 30-day, 90-day, and 1-year mortality, 30-day and 90-day acute readmission, 90-day postoperative complications, and reoperation. Individual complications predicted include acute kidney injury (AKI), cardiac arrhythmia, delirium, gastrointestinal (GI) bleeding, haemorrhage, implant or graft complication, myocardial event (comprising cardiac arrest or myocardial infarction), pneumonia, respiratory failure, sepsis, shock, surgical site infection (SSI), stroke, urinary tract infection (UTI) and venous thromboembolism (VTE). Complications were defined based on ICD-10 codes from the index admission and subsequent hospital readmissions within 90 days of surgery (see Table A1).

#### Discrete outcomes

Discrete target outcomes were days alive and out of hospital (DAOH_90_) at 90 days, and postoperative length of stay (LOS_0_), expressed in days. The LOS_0_ outcome was capped at 90 days.

### Data processing and missing data handling

The primary analysis includes all patients, including those with missing data as our modelling strategy natively handles missing values. A sensitivity analysis was also performed with a complete case analysis whereby patients with missing data were removed. In the sensitivity analysis, 545,242 patients were removed, mainly due to missing ASA scores. The full list of features and data distributions among the different sets are presented in Appendix B – Data characteristics. Categorical features (sex, ethnicity, admission acuity, admission type, surgical specialty, and surgical sub-specialty) were encoded with an ordinal encoder before training and inference.

### Model training

#### Binary outcomes

A histogram gradient boosting (HGB) classifier model was trained for each binary target to predict the probability of occurrence. Models were implemented using the scikit-learn Python library. The models discretised continuous features into a maximum of 255 bins to accelerate the splitting process. The architecture was optimised using a leaf-wise growth strategy with a maximum of 256 leaves per tree and a minimum of 512 samples per leaf. The models were trained for a maximum of 300 iterations. The fitting was stopped early if the loss of a validation set comprising 10% of the training data did not improve for 10 consecutive iterations. The learning rate was 0.01.

Isotonic regression models were trained using the 2023 calibration dataset to recalibrate the predicted probabilities from the HGB models if needed. The calibration curves were used to determine whether a model should be recalibrated or not. In total 12 models were recalibrated: any complications, AKI, delirium, haemorrhage, GI bleeding, 1-year mortality, respiratory failure, sepsis, shock, stroke, UTI, and VTE based on visual and quantitative assessment (using the integrated calibration index (ICI); described below).

#### Discrete outcomes

An OrdBoost regressor was fitted for each of the discrete outcomes. This approach developed in previous work,^15^ optimised the prediction of zero inflated, highly skewed variables such as DAOH, whilst simultaneously offering uncertainty estimates in addition to point predictions. In brief, the data was binned into K categories and classifiers were fit in an ordinal fashion. Both distributions were binned by the OrdBoost model with larger bins in regions with less data and finer bins in those with more data (see Figure B1). A quantile bin mapper was used to compute the intra-bin quantiles at 0.1, 0.25, 0.5, 0.75, and 0.9, and converted the output back into the target range. The model produced a cumulative distribution function (CDF) for each sample.

The DAOH model used bin edges [1, 31, 61, 71, 76, 80, 82, 84, 86, 88] and the LOS model used bin edges [1, 3, 5, 7, 9, 13, 18, 28, 58, 88] to discretise the data. The underlying classifiers were HGB models, fitted with the same hyperparameters as the binary outcomes, except for the learning rate which was set to 0.05.

### Evaluation

#### Binary outcomes

Discrimination was assessed using the receiver operating characteristic (ROC) curve and the area under the receiver operating characteristic curve (AUROC). The 95% confidence intervals were computed using the bootstrap method with 1,000 resamples.

Calibration was assessed visually with calibration curves and quantitatively with the ICI.^19^ A spline-based calibration strategy was implemented with the *pysplinecalib* Python package.^20^ The calibration curves were plotted with 95% confidence intervals calculated via bootstrapping with 1,000 iterations and computed with the held out 2024 test set. The ICI is defined as

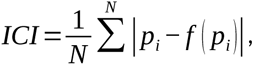

where *p_i_* is the probability of risk for patient *i* and *f* (*p_i_*) is the estimate from the smooth calibration curve. Therefore, ICI is a weighted mean difference between observed and predicted probabilities. It provides a numerical estimation of the calibration over the entire range of predicted probabilities and is weighted by the empirical probability distribution.

Both AUROC and ICI were used to evaluate the model during training using the k-fold cross-validation method with k = 10.

#### Discrete outcomes

The overall accuracy of the predictions for discrete outcomes was quantified with the continuous ranking probability score (CRPS), a proper scoring rule used to evaluate CDFs,^21^ and the mean absolute error (MAE). The model calibration was visually evaluated with the marginal calibration curve and the PIT histogram.^21–23^ To also provide quantitative metrics in addition to the visual assessment, the marginal calibration area (MCA) was computed by integrating the marginal calibration curve, and the PIT α score was computed, which measures the distance between the histogram and the uniform histogram. In both cases, a smaller value indicated better calibration, with perfect calibration achieved if the value was 0. Finally, the prediction intervals were evaluated by computing the coverage reliability and the sharpness.^21^

Similarly to the binary outcomes, a k-fold cross-validation strategy was implemented with k = 10 during the training and metrics were computed for each fold.

### Geographic validation

A geographic validation of the models was performed with a leave-one-site-out strategy. Each model was trained on all districts but one, which was used for the evaluation. All metrics (AUROC and ICI for binary models, and CRPS, MAE, MCA, and PIT α for discrete models) were computed on the held-out data.

### Model fairness

Fairness was assessed via stratified calibration and discrimination analysis to ensure predictive parity. The AUROC and ICI metrics were calculated using the 2024 test set, stratified by ethnicity, sex, age ([18, 49] and ≥50), surgical acuity (acute vs elective surgery) and district for the binary outcomes. For the discrete outcomes, a similar strategy was employed with the MAE, CRPS, MCA, and PIT α.

## Results

The training cohort included 2,239,441 patients (58.5 % female; median (IQR) age 48 (32 – 65) years). The calibration cohort included 177,395 patients (58.7 % female; median age 50 (33 – 67) years). The test cohort included 168,750 patients (61.1 % female; median age 51 (34 – 68) years). The 22 binary outcomes and their prevalence in the training, calibration, and test sets are presented in Table B2. The data distributions of the test set for the DAOH_90_ and LOS_0_ discrete outcomes before and after the binning process are presented in Figure B1. The DAOH_90_ distribution was zero-inflated due to patients never leaving the hospital within 90 days (corresponding to patients dying in hospital or not being discharged within 90 days) and left-skewed. Conversely, the LOS_0_ distribution was right-skewed with a small spike at the capped value of 90 days.

### Model training and cross-validation results

The results from the 10-fold cross-validation are presented in Table C1 for the binary outcomes and Table C2 for the discrete outcomes. The binary models demonstrated excellent discrimination with AUROC values > 0.8, except when predicting 30-day and 90-day readmission (0.70 and 0.71) and haemorrhage (0.78). The training ICI was very low for most outcomes with weighted mean differences between observed and predicted values ≤ 0.5% for all outcomes, except the any complication outcome (1.00%). Therefore, on average, models predictions differed from the observed event probability by 1% or less indicating excellent calibration.

The models for the discrete outcomes achieved high accuracy during training with a mean CRPS across folds of 2.80 ± 0.01 and 1.16 ± 0.01 days for the DAOH_90_ and LOS_0_ outcome, respectively and an average MAE across folds of 3.72 ± 0.02 and 1.54 ± 0.01 days, respectively. The models also exhibited excellent calibration during training with MCA and PIT α of 0.03 ± 0.01 and 0.01 ± 0.01 for the DAOH_90_ model and 0.02 ± 0.00 and 0.02 ± 0.00 for the LOS_0_ model.

### Geographic cross-validation results

The leave-one-site-out validation measured the performance of the models across the different districts. The results are summarised as mean and standard deviation in Table D1 for the binary outcomes and Table D2 for the discrete outcomes. The complete tables with results per site are in the Supplementary Materials Table 4 and 5. The mean AUROC values were similar to the ones obtained during the 10-fold cross-validation, with small standard deviations ≤ 0.02. The ICI scores displayed higher means and deviations than in the 10-fold cross-validation, however, ICI values remained below 1.40%, on average.

The discrete outcomes were more sensitive to the leave-one-site-out validation with larger standard deviations than with the 10-fold cross-validation. The CRPS, MAE and PIT α values were similar to the values obtained from the cross-validation for both outcomes, however, the MCA was higher at 0.27 ± 0.22 and 0.18 ± 0.07, for the DAOH_90_ and the LOS_0_ outcomes, respectively. The higher standard deviations could be caused by the number of patients per site, with smaller districts with fewer patients generating higher MCA values.

### Temporal validation results

Performance with the test set from the 2024 cohort confirmed strong discrimination performance was retained, with narrow confidence intervals (see Table 1). Three outcomes (30- and 90-day acute readmission, haemorrhage) had AUROC values between 0.68 and 0.78. The ROC curves are displayed in the Supplementary Figures 4 and 5. Models were generally very well calibrated when visually assessed for all predicted outcomes, with only small deviations from perfect calibration for the majority of outcomes. A summary of the direction of the miscalibration for each outcome is presented in Figure 1. The mean calibration error (MCE) was negative, corresponding to underestimating risk, for 10/22 outcomes (30- and 90-day acute readmission, AKI, delirium, haemorrhage, implant/graft complication, pneumonia, shock, stroke, and VTE), and positive for the remaining 12 (30- and 90-day mortality, 1-year mortality, reoperation, any complications, cardiac arrhythmia, GI bleeding, myocardial event, respiratory failure, sepsis, SSI, and UTI). Nevertheless, the MCE was small, with values ranging between −0.004 and 0.005. The ICI values also reflected the overall excellent calibration with low values (see Table 1) and narrow confidence intervals, indicating relatively minor degrees of miscalibration. Because the ICI is weighted by data density, these results showed that the models were very well calibrated in the data dense regions, where most patients will be.

**Figure 1:**
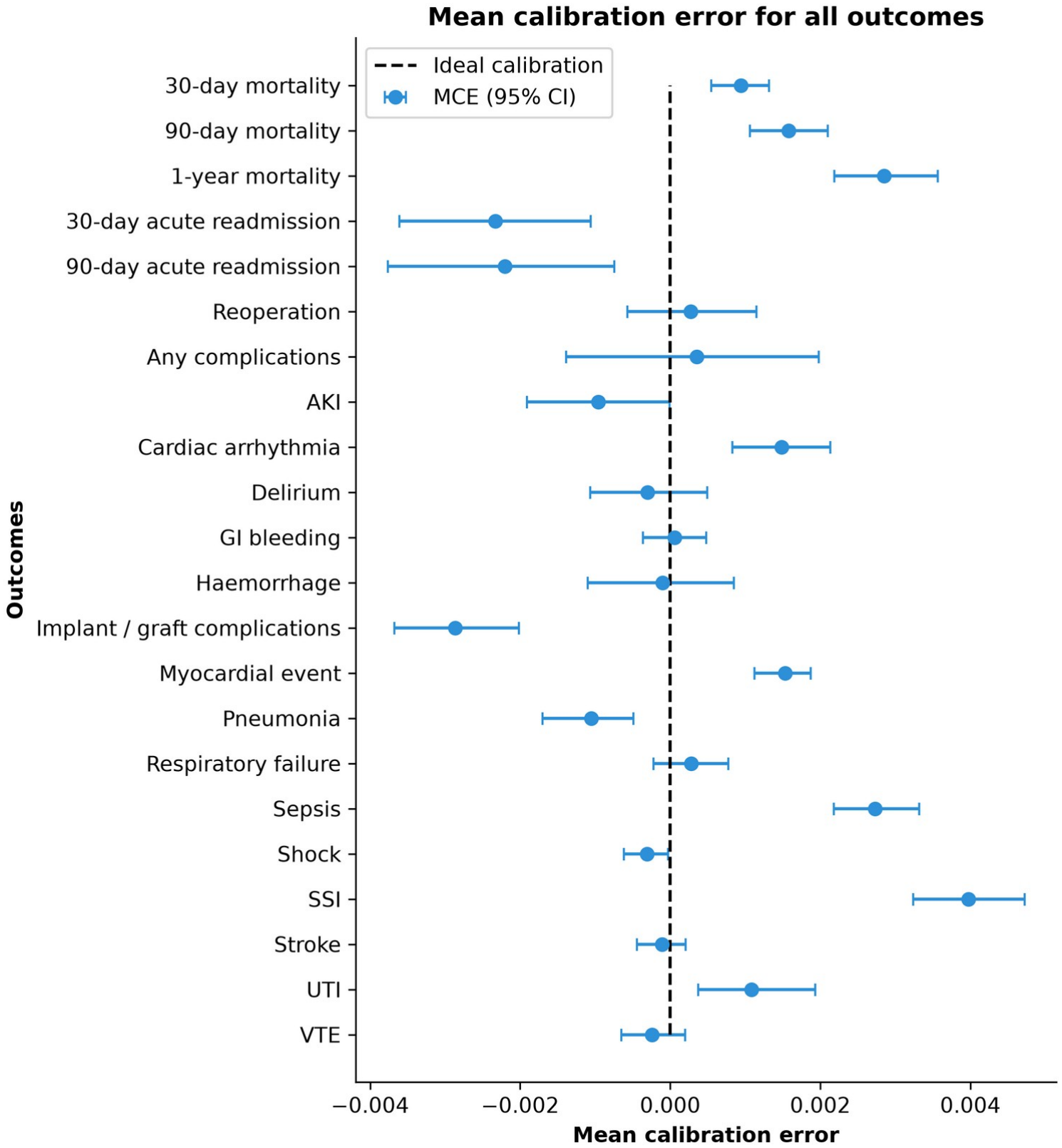
Summary calibration for all binary outcomes. The mean calibration error showed the average direction of the miscalibration. Most outcomes overrestimated risk.

**Table 1:**
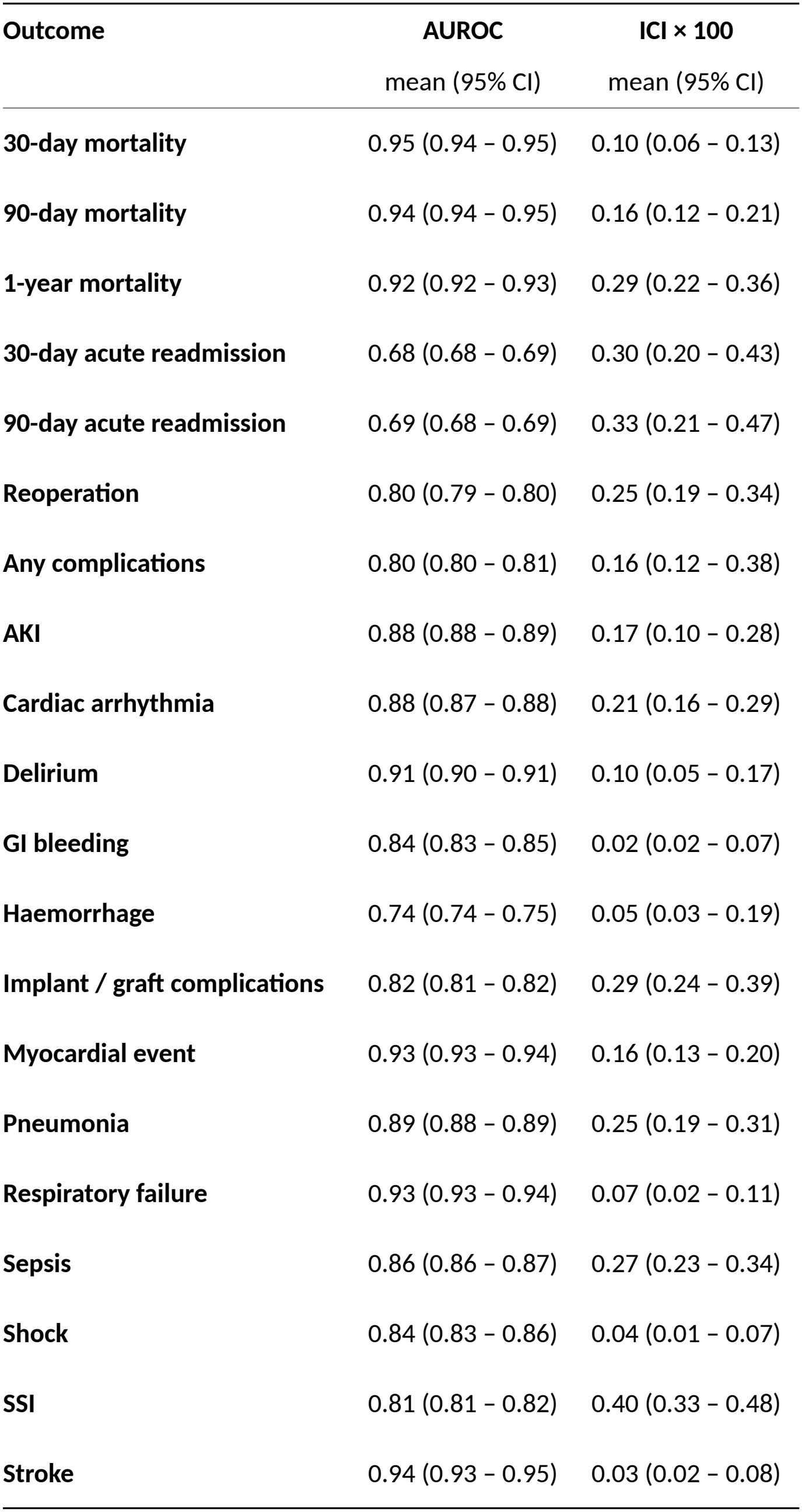
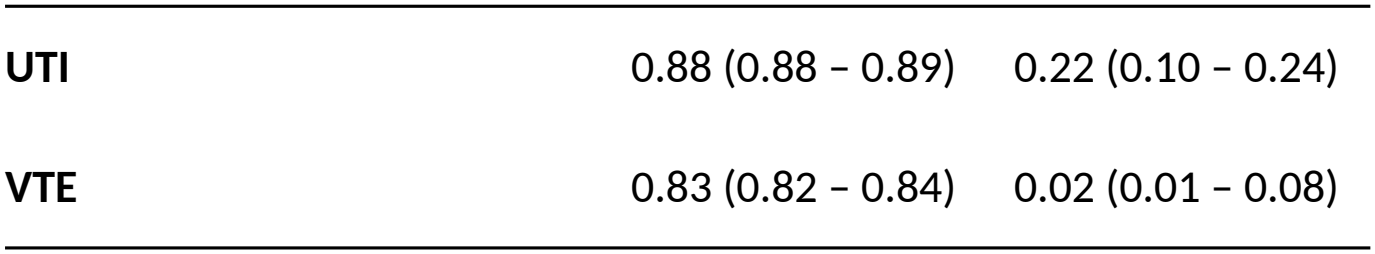
Temporal validation for the binary outcomes with 95% confidence intervals from 1,000 bootstrap iterations.

| **Outcome** | **AUROC**<br>mean (95% CI) | **ICI × 100**<br>mean (95% CI) |
|---|---|---|
| **30-day mortality** | 0.95 (0.94 – 0.95) | 0.10 (0.06 – 0.13) |
| **90-day mortality** | 0.94 (0.94 – 0.95) | 0.16 (0.12 – 0.21) |
| **1-year mortality** | 0.92 (0.92 – 0.93) | 0.29 (0.22 – 0.36) |
| **30-day acute readmission** | 0.68 (0.68 – 0.69) | 0.30 (0.20 – 0.43) |
| **90-day acute readmission** | 0.69 (0.68 – 0.69) | 0.33 (0.21 – 0.47) |
| **Reoperation** | 0.80 (0.79 – 0.80) | 0.25 (0.19 – 0.34) |
| **Any complications** | 0.80 (0.80 – 0.81) | 0.16 (0.12 – 0.38) |
| **AKI** | 0.88 (0.88 – 0.89) | 0.17 (0.10 – 0.28) |
| **Cardiac arrhythmia** | 0.88 (0.87 – 0.88) | 0.21 (0.16 – 0.29) |
| **Delirium** | 0.91 (0.90 – 0.91) | 0.10 (0.05 – 0.17) |
| **GI bleeding** | 0.84 (0.83 – 0.85) | 0.02 (0.02 – 0.07) |
| **Haemorrhage** | 0.74 (0.74 – 0.75) | 0.05 (0.03 – 0.19) |
| **Implant / graft complications** | 0.82 (0.81 – 0.82) | 0.29 (0.24 – 0.39) |
| **Myocardial event** | 0.93 (0.93 – 0.94) | 0.16 (0.13 – 0.20) |
| **Pneumonia** | 0.89 (0.88 – 0.89) | 0.25 (0.19 – 0.31) |
| **Respiratory failure** | 0.93 (0.93 – 0.94) | 0.07 (0.02 – 0.11) |
| **Sepsis** | 0.86 (0.86 – 0.87) | 0.27 (0.23 – 0.34) |
| **Shock** | 0.84 (0.83 – 0.86) | 0.04 (0.01 – 0.07) |
| **SSI** | 0.81 (0.81 – 0.82) | 0.40 (0.33 – 0.48) |
| **Stroke** | 0.94 (0.93 – 0.95) | 0.03 (0.02 – 0.08) |
| **UTI** | 0.88 (0.88 – 0.89) | 0.22 (0.10 – 0.24) |
| **VTE** | 0.83 (0.82 – 0.84) | 0.02 (0.01 – 0.08) |

To further optimise calibration, isotonic recalibration was applied to 12 outcomes (any complications, AKI, delirium, haemorrhage, GI bleeding, 1-year mortality, respiratory failure, sepsis, shock, stroke, UTI, and VTE) based on visual improvements to the calibration plot. Supplementary Figures 6 and 7 show the spline-based calibration curve with 95% confidence intervals and the prediction distributions on a logarithmic scale. The prediction distributions showed the skew in the data, with most patients situated in the lower probability region. The calibration curves were close to the ideal calibration line in the data dense regions. The confidence intervals reflected the lower volumes of data in the upper region with wider ranges but almost always included the ideal calibration line within the confidence boundaries.

Temporal validation for the discrete outcomes showed that performances were maintained on the 2024 cohort for most metrics (see Table 2). The marginal calibration area was the most affected by temporal drift increasing by a factor of 30 compared to training. The marginal calibration curves and PIT histograms with 95% CI are displayed in Supplementary Figure 8, with both indicated a small systematic bias in the predictions where the DAOH_90_ model underestimated the true DAOH_90_ values, and in contrast, the LOS_0_ model overestimated the length of stay. However, the MCA, which represents the mean bias, was clinically insignificant at 0.89 (0.84 – 0.94) and 0.31 (0.29 – 0.33) days for the DAOH_90_ and the LOS_0_ models, respectively. Furthermore, the prediction intervals were both informative and sharp. The coverage for a 95% nominal coverage rate was 98% and 90% with mean interval widths of 26.2 and 10.9 days, for the DAOH_90_ and LOS_0_ models, respectively. The coverage rate and sharpness for all significance levels between 5% and 95% are displayed in Supplementary Figure 9.

**Table 2:** Temporal validation of the discrete outcome models with 95% confidence intervals from 1,000 bootstrap iterations.

| **Outcome** | **CRPS (days)** | **MAE (days)** | **MCA (days)** | **PIT α** |
|  | mean (95% CI) | mean (95% CI) | mean (95% CI) | mean (95% CI) |
|---|---|---|---|---|
| **DAOH<sub>90</sub>** | 2.95 (2.92 – 2.99) | 3.90 (3.85 – 3.95) | 0.89 (0.84 – 0.94) | 0.06 (0.06 – 0.06) |
| **LOS<sub>0</sub>** | 1.34 (1.32 – 1.35) | 1.79 (1.77 – 1.81) | 0.31 (0.29 – 0.33) | 0.05 (0.05 – 0.06) |

### Fairness evaluation results

A fairness evaluation was conducted across specified subgroups to evaluate bias. Figure 2 displays heatmaps of the differences in the AUROC (Panel A) and the ICI (Panel B) between the full test set by age, sex, surgical acuity, and ethnicity subgroups. The primary differences in the AUROC values occurred in those aged ≥ 51 and the MELAA/Other strata. Overall, the models performed well in the different strata with some strata outperforming the results from the full dataset. Calibration remained strong across all strata with values never exceeding 2%. The heatmaps only showed the sex, age, surgical acuity, and ethnicity strata, however, the full results with 95% confidence intervals are available in the Supplementary Materials Table 6, which included geographical results from the different districts. The results were similar across the different districts.

**Figure 2:**
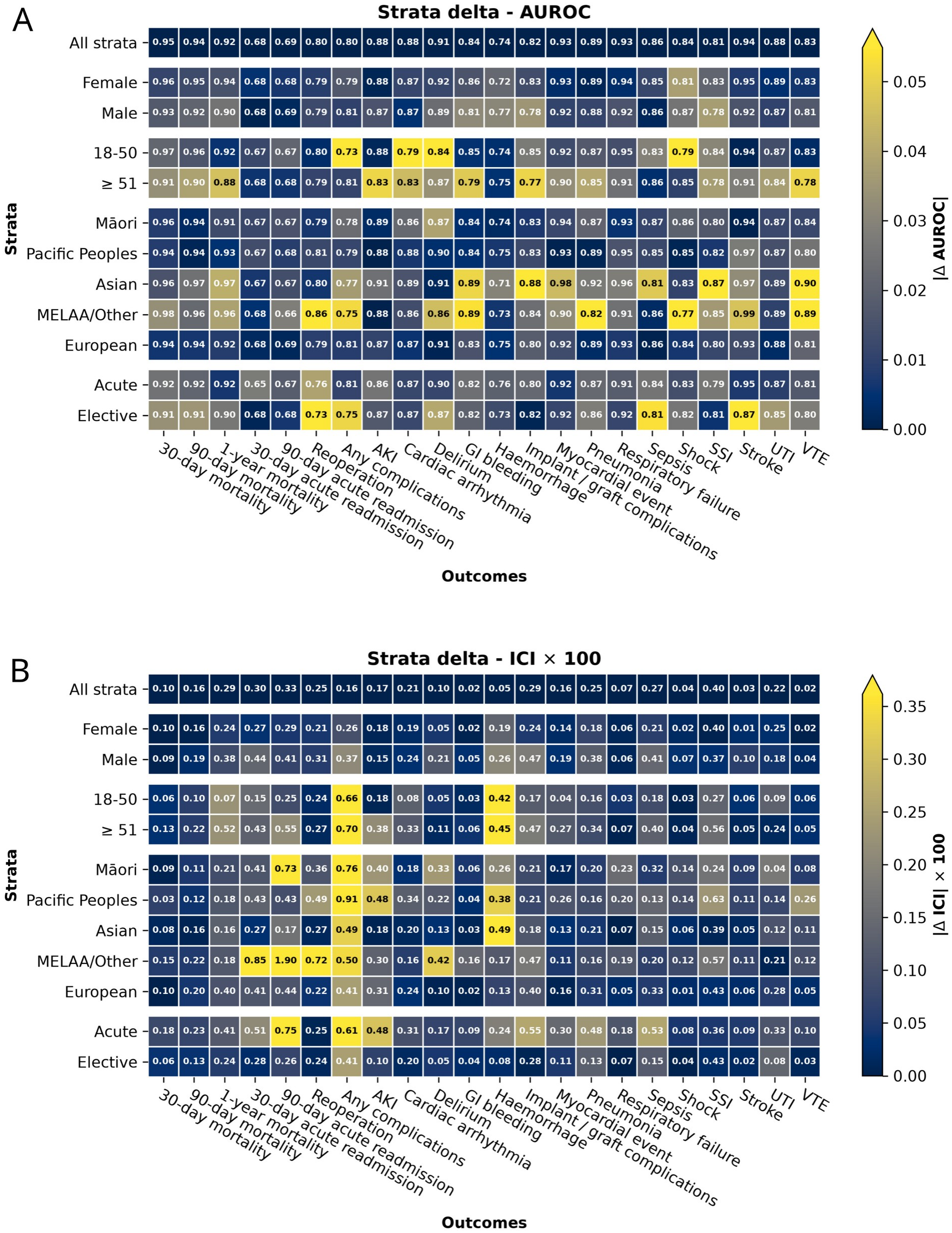
Summary heatmap of the fairness evaluation for the binary outcomes. Bias in the model against age, sex, and ethnicity were evaluated. Colour indicated the absolute difference with the ‘All strata’ row. The numbers in the cells were the actual values of the metrics. The models had lower AUROC values for the ≥ 51 age group and the MELAA/Other strata. Calibration remained strong, except for the 30 and 90 day acute readmission outcomes, specifically for the MELAA/Other strata. Nevertheless, the ICI remained below 2% for all models and strata.

A similar fairness evaluation was performed for the discrete outcomes and the summary heatmaps are presented in Figure 3. Most groups showed improved performances compared to the overall model, except those aged ≥ 51, the Acute, and the European ethnicity groups. The complete results with 95% CI are available in the Supplementary Materials Table 7.

**Figure 3:**
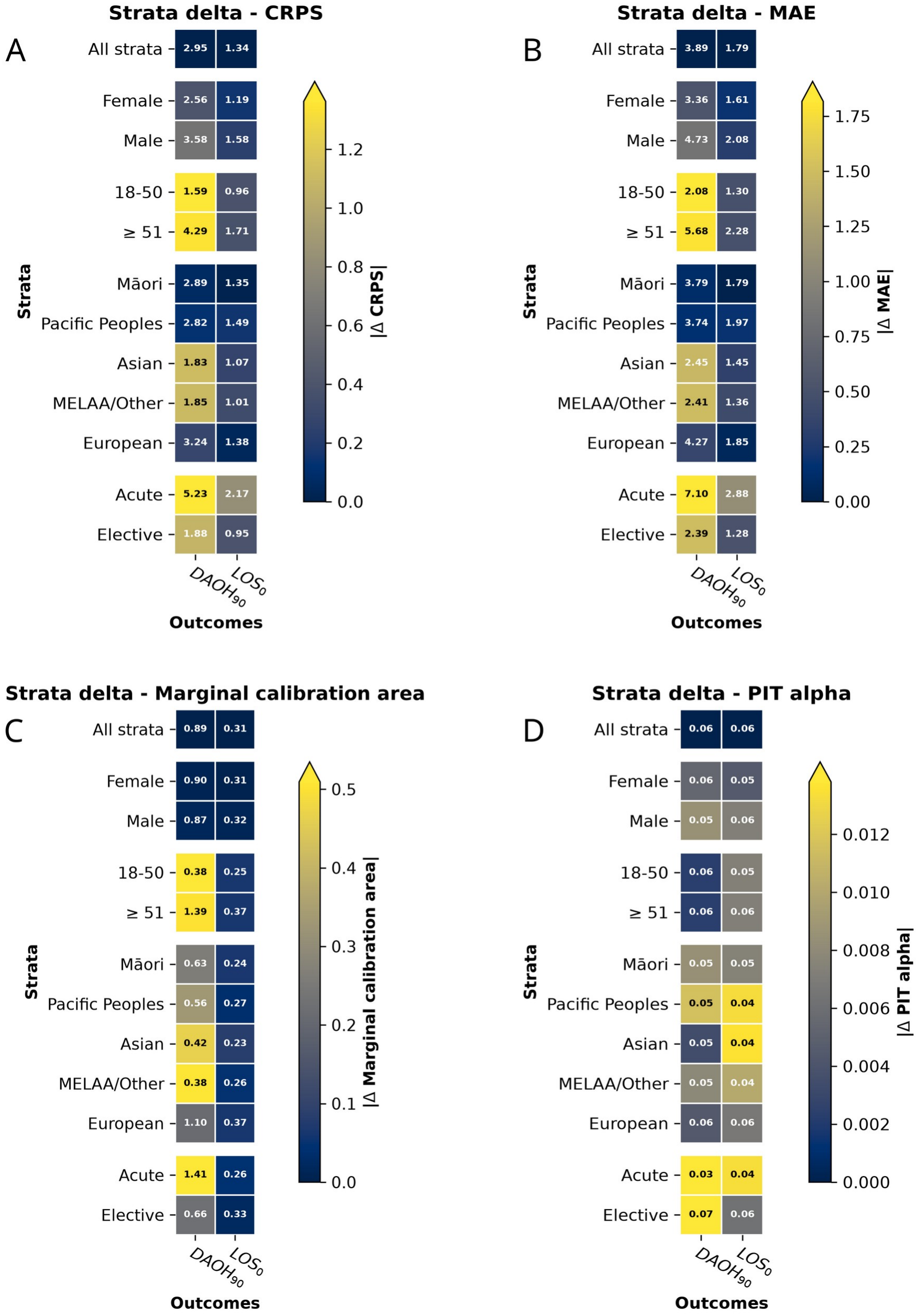
Summary heatmap of the fairness evaluation for the discrete outcomes. Bias in the model against age, sex, and ethnicity were evaluated. Colour indicated the absolute difference with the ‘All strata’ row. The numbers in the cells were the actual values. The group that exhibited the most changes was the ≥ 51 and Acute groups with higher MAE, CRPS, and MCA. In contrast, the 18 – 50 group, showed improved performances.

### Sensitivity to missing values

The underlying models were able to natively handle the missing values. Nevertheless, a sensitivity analysis was conducted where the model hyperparameters were kept, but cases containing missing values were removed. Overall, the models performed better with the missing values than without (see Table E1 and Table E2). These results were expected given that 21% of the ASA scores were missing in the training set (see Table B1). The complete tables for the fairness evaluation are in the Supplementary Materials Table 8 and 9.

## Discussion

This study presents the development, geographic validation, and contemporaneous temporal validation, of a national surgical risk estimator for 24 postoperative outcomes with robust fairness evaluation. Using ML-based models, high discrimination was achieved for the vast majority of outcomes, and probability estimates generated by the models were well calibrated so as to be suitable to guide clinical decision making. The models exhibited high levels of accuracy, good calibration, and informative prediction intervals across the range of postoperative outcomes relating to morbidity, mortality, and health service utilisation. To improve the utility of ASSURE, a simple-to-use graphical user interface, freely accessible online was also developed (app.assure.cloud.edu.au).

ASSURE was designed to be a scalable postoperative risk platform for clinicians and patients offering the abilitiy to predict a wide range of morbidity, mortality, and healthcare utilisation outcomes after surgery. ASSURE provides a nationally validated tool that for perioperative risk assessment was highlighted as an important component of perioperative care per the Perioperative Medicine Framework compiled by the tripartite organizations of Australian and New Zealand College of Anesthetists (ANZCA), Australian Society of Anesthetists, and New Zealand Society of Anesthetists.^24^ To augment this initiative, ASSURE presents personalised prognostic information for 24 outcomes to inform shared-decision making, patient counselling discussions, and individualised risk stratification. These predictions are envisioned to guide resource allocation, anaesthetic triage, and use of intensive care resources.

This work extended upon the previous nzRISK calculator in several respects. nzRISK was developed in a national cohort of 360,140 patients using traditional regression-based approaches, and showed excellent discrimination and calibration for 30-day, 1-year, and 2-year mortality with AUROC values of 0.921, 0.904 and 0.895 respectively and calibration slopes between 1.12 and 1.02.^4^ ASSURE expanded upon nzRISK with the inclusion of additional morbidity outcomes, improved performance using modern ML approaches and a larger representative training dataset of >2.2 million patients. These advances were achieved whilst retaining high AUROC values, calibration performance, and demonstrable contemporaneous performance. A comparison between the two models was performed on a modified version of the test set to fit the nzRISK development cohort eligibility criteria (see Supplementary Methods) showing that ASSURE achieved superior discrimination and calibration (Supplementary Table 3). We also incorporate updated predictive modelling methods and evaluation strategies that have become core predictive modelling recommendations in recent years,^16,25^ including use of cross-validation, as well as geographic and temporal validation in place of a single stratified split evaluation.

Novel modelling strategies were incorporated for prediction of discrete health service use metrics with challenging data distributions. Previously, Holodinsky et al. showed that ML models were better than statistical models at predicting DAOH_90_, however, no model clearly outperformed the others.^14^ A more recent study, predicted DAOH_90_ for patients with gastrointestinal cancer and achieved strong accuracy and good calibration, but also did not capture the significant number of patients with DAOH_90_ of zero.^26^ In contrast, our custom OrdBoost model was able to capture some of the zero-inflation and the right skew in generated predictions. The models had good accuracy, with MAE values of 3.8 and 1.7 days for the DAOH_90_ and the LOS_0_ models, respectively. The CRPS, which generalises the MAE, were also low for both models. Moreover, the models had good calibration albeit with a tendency towards over-estimating length of stay and underestimating days alive and out of hospital in data sparse regions of LOS_0_ and DAOH_90_ distributions, although not at clinically significant magnitudes. Unlike other regression models, our OrdBoost strategy also provides uncertainty estimates for predictions using prediction intervals (PIs) alongside the point-estimate, offering users of ASSURE an idea of the uncertainty around predictions. The 95% PIs were informative with both models having good coverage for DAOH_90_ (98%) and LOS_0_ (94%) and small widths, on average 26.2 and 10.9 days, respectively.

Model calibration is a key parameter for clinically useful predictive models. The accuracy of the predicted risk estimates is imperative, as these numeric estimates, and often not binary classification predictions, that are used to inform clinical practice. A particular challenge when modelling outcomes such as surgical morbidity and mortality events, is the rarity of the outcome, limiting the ability of the ML model to learn prognostic associations.^27^ Many strategies exist in the ML literature to address this limitation, however, often such strategies systematically induce miscalibration, which we have previously shown could lead to inappropriate clinical decision making.^28^ Hence, leveraging the large and nationally exhaustive sample size for model development, the models were fitted using the natural prevalence of each outcome, retaining probabilistic accuracy at deployment, shown by the calibration curves.

This work has several limitations. First, the use of ICI as a quantitative measure of calibration should be noted to be a weighted measure based on the population density such that rare complications, like myocardial events, may appear poorly calibrated at higher predicted risk estimates where few samples exist. However, this weighting prioritses the range where most patients lie, so the estimates are accurate for the majority of patients. Second, readmissions were the most challenging outcomes to reliably predict, likely reflecting the multifactorial causes leading to hospital readmission not entirely captured by available predictors. This is consistent with a recent study by Xu et al. in a national cohort of patients undergoing colorectal cancer surgery, where routinely captured patient-factors were inadequate to accurately predict readmission risk, even when incorporating postoperative complications.^29^ Other reports also found the same.^30,31^ Hence, some caution should be applied when interpreting estimated readmission risk, however, high calibration performance, means it remains a useful endpoint with regard to probabilistic accuracy. Furthermore, reliance on routinely collected administrative data may have resulted in incomplete ascertainment and misclassification of postoperative complications, particularly with potential variation in coding practices between hospitals and over time.

Strengths of the work include a large and nationally comprehensive dataset, with reliably coded outcomes data. Complication coding has been used in previous work and demonstrates high face validity, having been reported in several previous national cohort studies in surgery.^13,29,32–36^ Further work is underway to validate NMDS complication coding against data captured in randomized controlled trials conducted within Australia and New Zealand clinical trial networks. This study also closely followed the reporting recommendations of Van Calster et al,^17^ the TRIPOD+AI guidelines,^16^ with bias and fairness evaluation,^37^ cross-validation,^25^ geographic cross-validation and temporal external validation in contemporaneous data, supporting readiness for clinical use.

We present a national postoperative risk estimator for morbidity and mortality outcomes, to guide shared-decision making with patients. ASSURE is designed to be a comprehensive platform for patients, clinicians, and healthcare institutions, to guide individualised perioperative care. The ASSURE platform is ready for use in a user-friendly online portal: app.assure.cloud.edu.au.

## Supporting information

TRIPOD+AI checklist

## Data availability

Data can be obtained from the New Zealand Ministry of Health National Collections team. Requests can be made by contacting.

## Code availability

The web application can be accessed at app.assure.cloud.edu.au and source code on GitHub at https://github.com/Surgical-Recovery-and-Safety-Lab/assure-app

All the code used to fit the models and produce the results is available on GitHub at https://github.com/Surgical-Recovery-and-Safety-Lab/assure-eval

## Study

The present study did not involve patients or public during the design, conduct, reporting, interpretation, or dissemination. This was a retrospective study which was not registered.

