## Supplemental Materials for "A national platform for postoperative morbidity and mortality risk estimation"

**Authors and affiliations**

Mathias Roesler^1^, Cameron Wells^1,2^, Luke Boyle^3^, Malek Connor^4^, Ian Bissett^1,5^, Doug Campbell^3^, Greg O'Grady^1^, Chris Varghese^1^

1. Department of Surgery, University of Auckland, Auckland, New Zealand
2. Department of Surgery, Wellington Regional Hospital, Wellington, New Zealand
3. Department of Anaesthesia and Perioperative Medicine, Auckland City Hospital, Auckland, New Zealand
4. University of Canterbury, Christchurch, New Zealand
5. Department of Surgery, Auckland City Hospital, Auckland, New Zealand

**Corresponding author**

Dr Chris Varghese, MBChB, BmedSc (Hons)

Department of Surgery

University of Auckland

Auckland, New Zealand

**Email:** [**chris.varghese@auckland.ac.nz**](mailto:chris.varghese@aucklanduni.ac.nz)

**Supplementary Materials - Index**

| **Supplementary Methods** |  |
| --- | --- |
| Data | *pag. 3* |
| Outcomes | *pag. 3* |
| Evaluation | *pag. 3* |
| **Supplementary Tables** |  |
| Table 3 | *pag. 4* |
| Table 4 | *pag. 4* |
| Table 5 | *pag. 4* |
| Table 6 | *pag. 4* |
| Table 7 | *pag. 4* |
| Table 8 | *pag. 4* |
| Table 9 | *pag. 4* |
| **Supplementary Figures** |  |
| Figure 4 | *pag. 5* |
| Figure 5 | *pag. 6* |
| Figure 6 | *pag. 7* |
| Figure 7 | *pag. 8* |
| Figure 8 | *pag. 9* |
| Figure 9 | *pag. 10* |
| **Supplementary Appendixes** |  |
| Appendix A – Post-operative complication definitions | *pag. 11* |
| Appendix B – Data characteristics | *pag. 18* |
| Appendix C – Cross-validation training results | *pag. 23* |
| Appendix D – Geographic validation | *pag*. 25 |
| Appendix E – Sensitivity analysis results | *pag. 27* |

**Supplementary methods**

The supplementary methods describe the comparison between the nzRISK and the ASSURE models.

**Data**

The comparison between nzRISK and ASSURE was performed using the test data set from 2024. However, nzRISK was built with only non-cardiac surgeries and was not able to handle missing values like ASSURE. Thus, 2,687 patients that underwent cardiac surgery and 17,533 patients with a missing ASA score were removed from the test set. The test set was composed of 148,256 patients instead of the original 168,750.

**Outcomes**

nzRISK computed 30-day, 1-, and 2-year mortality outcomes, whereas ASSURE computed 30-, 90-day, and 1-year mortality. Thus, only the 30-day and 1-year mortality outcomes were compared.

**Evaluation**

Similarly to the main study binary outcomes, the models were compared on discrimination and calibration. The first was evaluated with the area under the ROC curve (AUROC) and the latter with the Integrated Calibration Index (ICI). The 95% confidence intervals were computed using the bootstrap method resampling 1,000 times.

**Supplementary Tables**

Table 3: AUROC and ICI of the nzRISK and ASSURE models.

| **Outcome** | **Model** | **AUROC** | **ICI (%)** |
| --- | --- | --- | --- |
|  |  | estimate (95% CI) | estimate (95% CI) |
| **30-day mortality** | nzRISK | 0.92 (0.91 – 0.93) | 0.86 (0.82 – 0.90) |
|  | ASSURE | 0.95 (0.95 – 0.96) | 0.09 (0.06 – 0.13) |
| **1-year mortality** | nzRISK | 0.89 (0.88 – 0.89) | 4.00 (3.91 – 4.10) |
|  | ASSURE | 0.93 (0.92 – 0.93) | 0.29 (0.22 – 0.36) |

Link to Table 4: https://doi.org/10.17608/k6.auckland.35454397

Link to Table 5: https://doi.org/10.17608/k6.auckland.35454427

Link to Table 6: https://doi.org/10.17608/k6.auckland.35454472

Link to Table 7: <https://doi.org/10.17608/k6.auckland.35454484>

Link to Table 8: <https://doi.org/10.17608/k6.auckland.35454493>

Link to Table 9: <https://doi.org/10.17608/k6.auckland.35454496>

**Supplementary Figures**

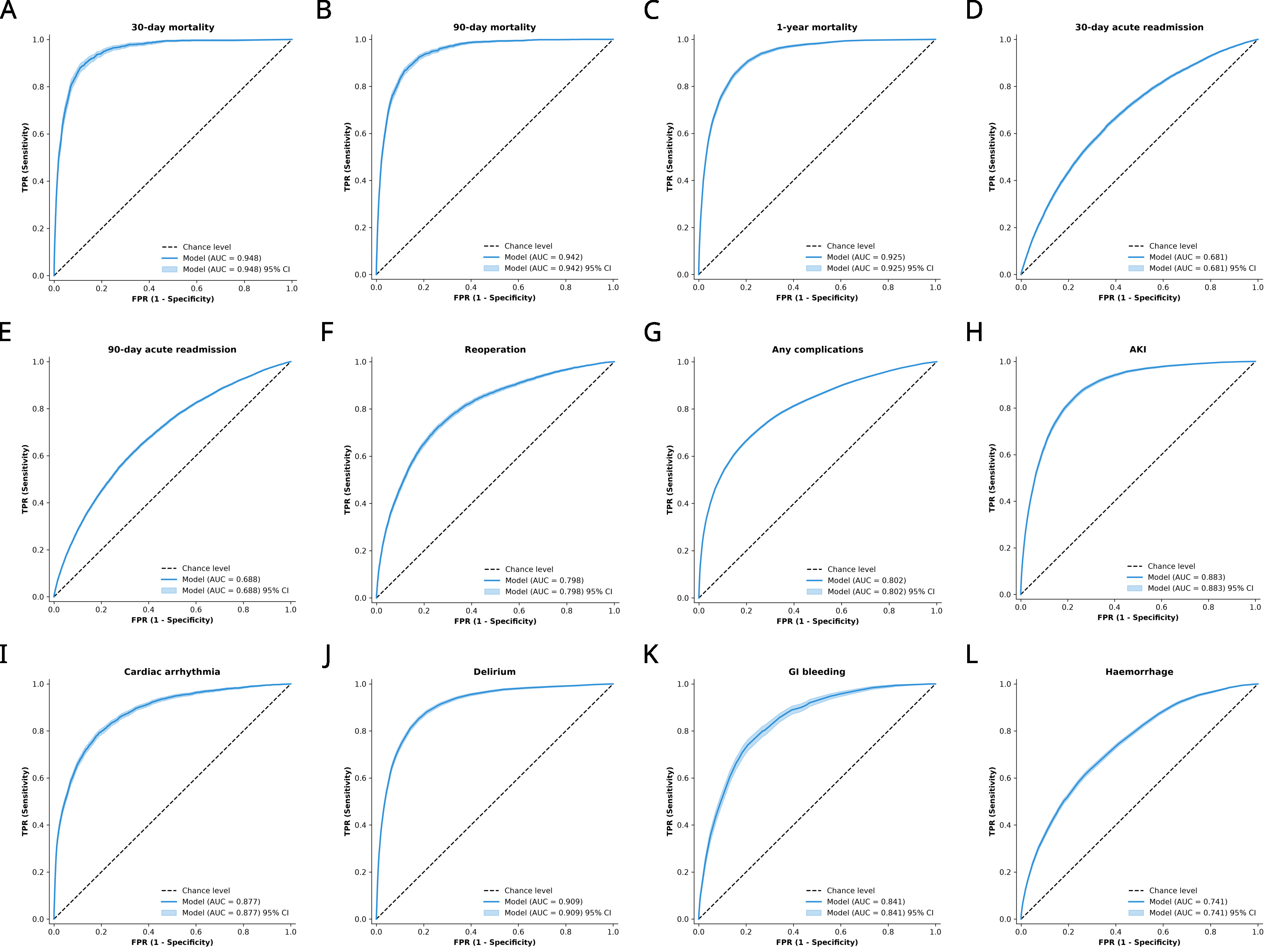
Figure 4: ROC curves for the binary outcomes. The shaded area represents the 95% confidence intervals. All outcomes showed strong discrimination, except for the readmission outcomes.

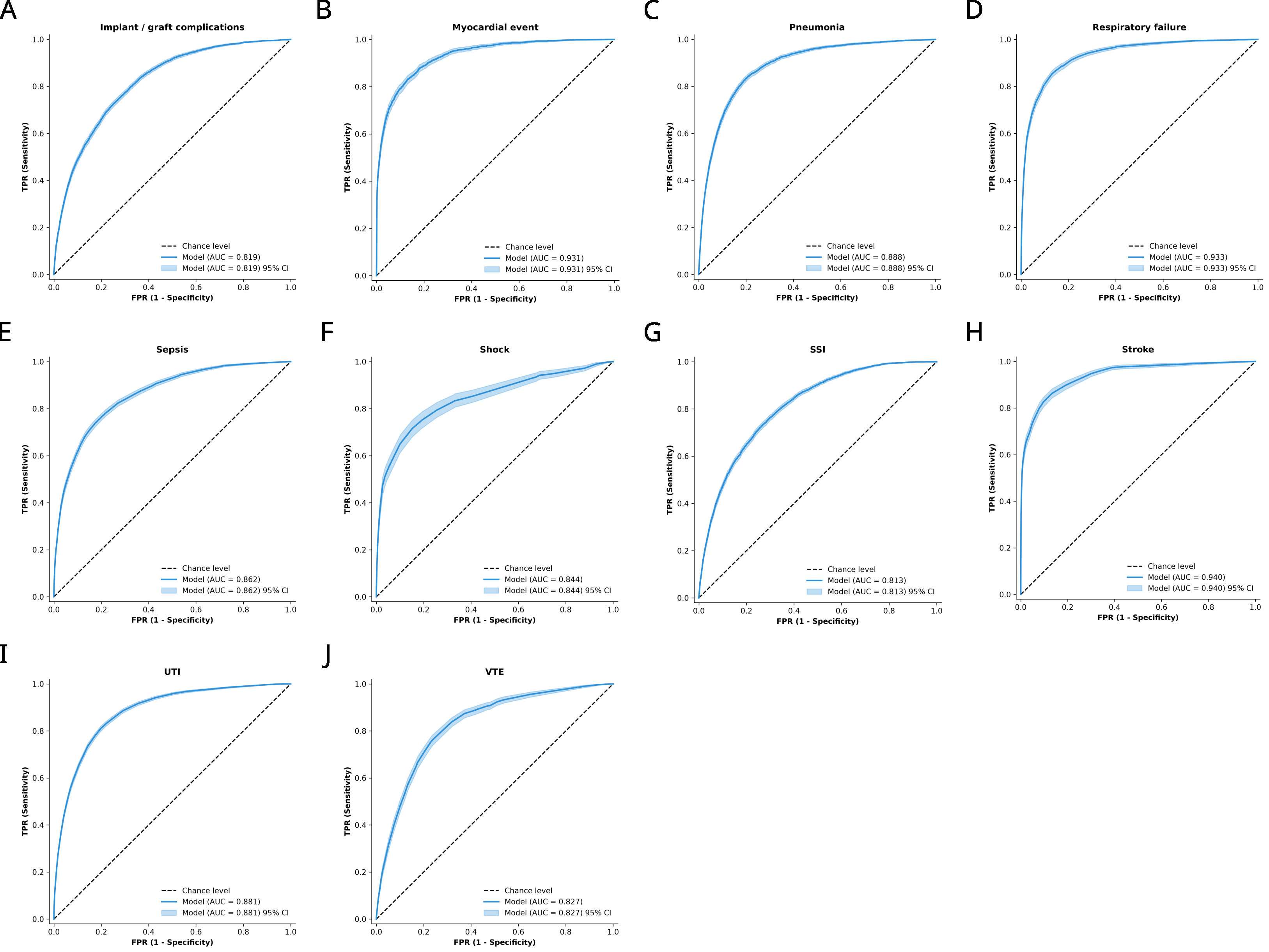
Figure 5: ROC curves for the binary outcomes. The shaded area represents the 95% confidence intervals. All outcomes showed strong discrimination.

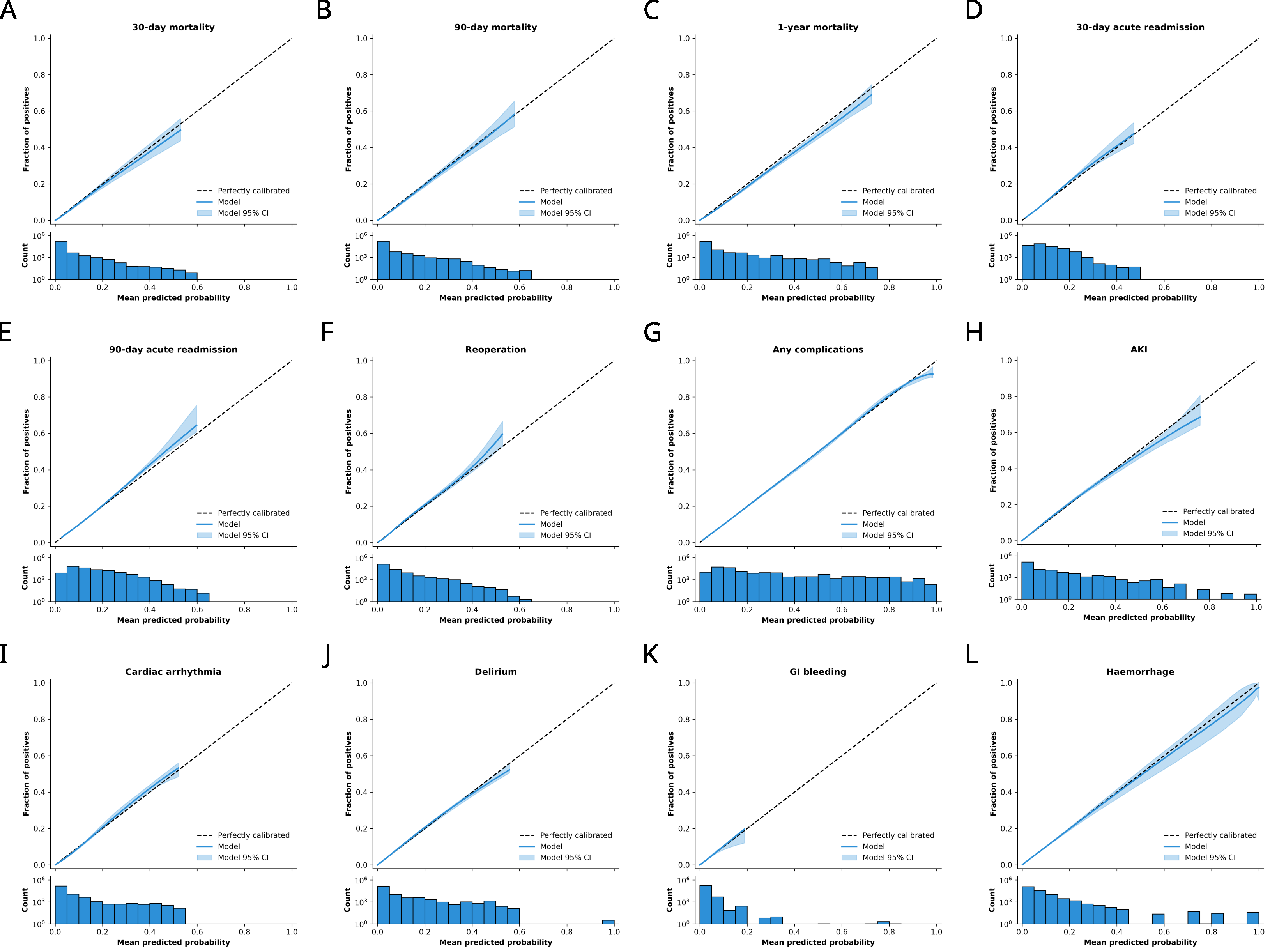
Figure 6: Spline-based calibration curves for the binary outcomes. The shaded area represents the 95% confidence interval. The histogram shows the data distribution in the 2024 test set for each outcome. The curves only covered the regions with data and excluded bins with less than 20 patients. The calibration curves followed the perfect calibration line in data dense regions. Confidence intervals almost always included the perfect calibration line.

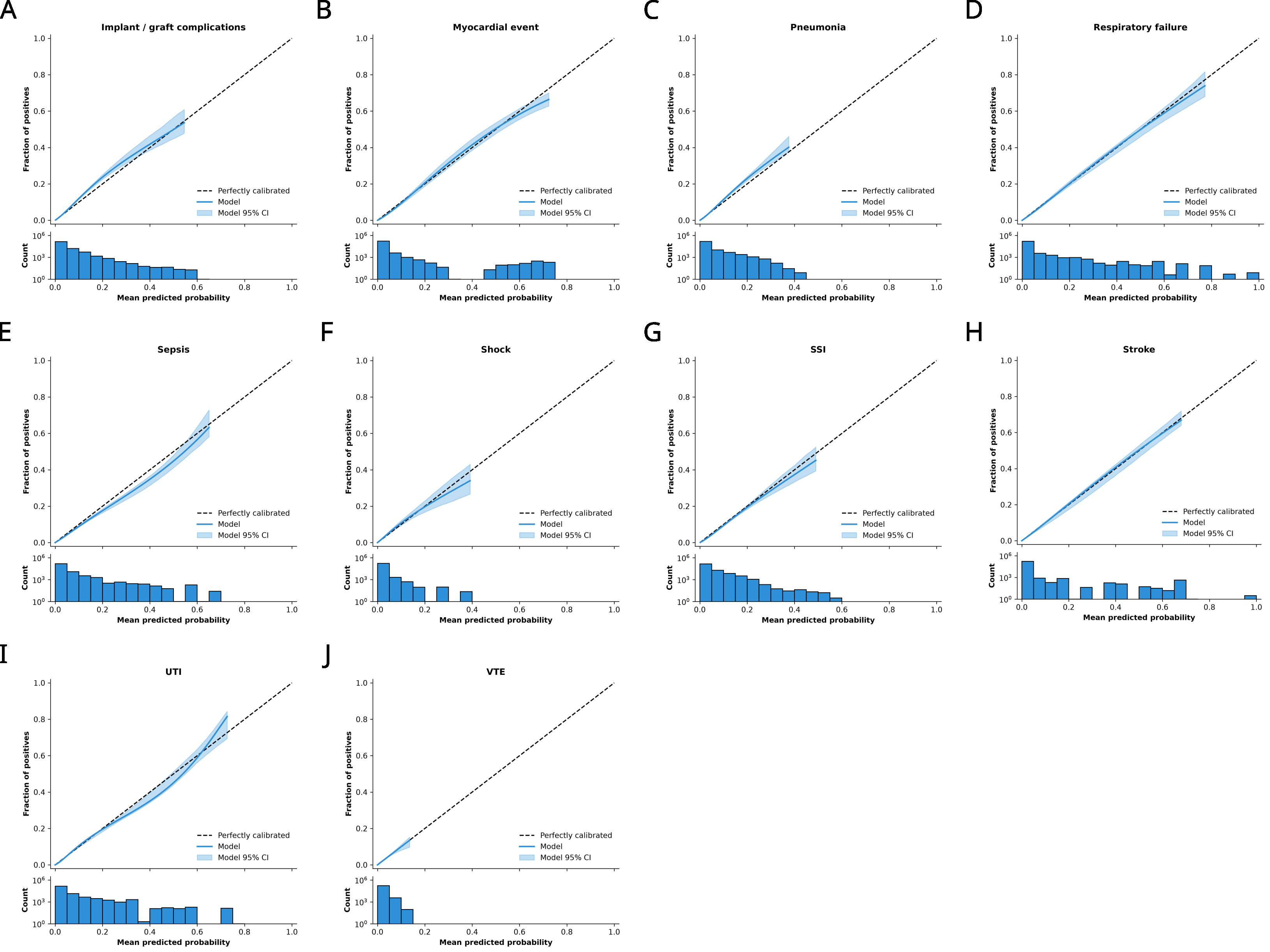
Figure 7: Spline-based calibration curves for the binary outcomes. The shaded area represents the 95% confidence interval. The histogram shows the data distribution in the 2024 test set for each outcome. The curves only covered the regions with data and excluded bins with less than 20 patients. The calibration curves mostly followed the perfect calibration line in data dense regions. Confidence intervals almost always included the perfect calibration line.

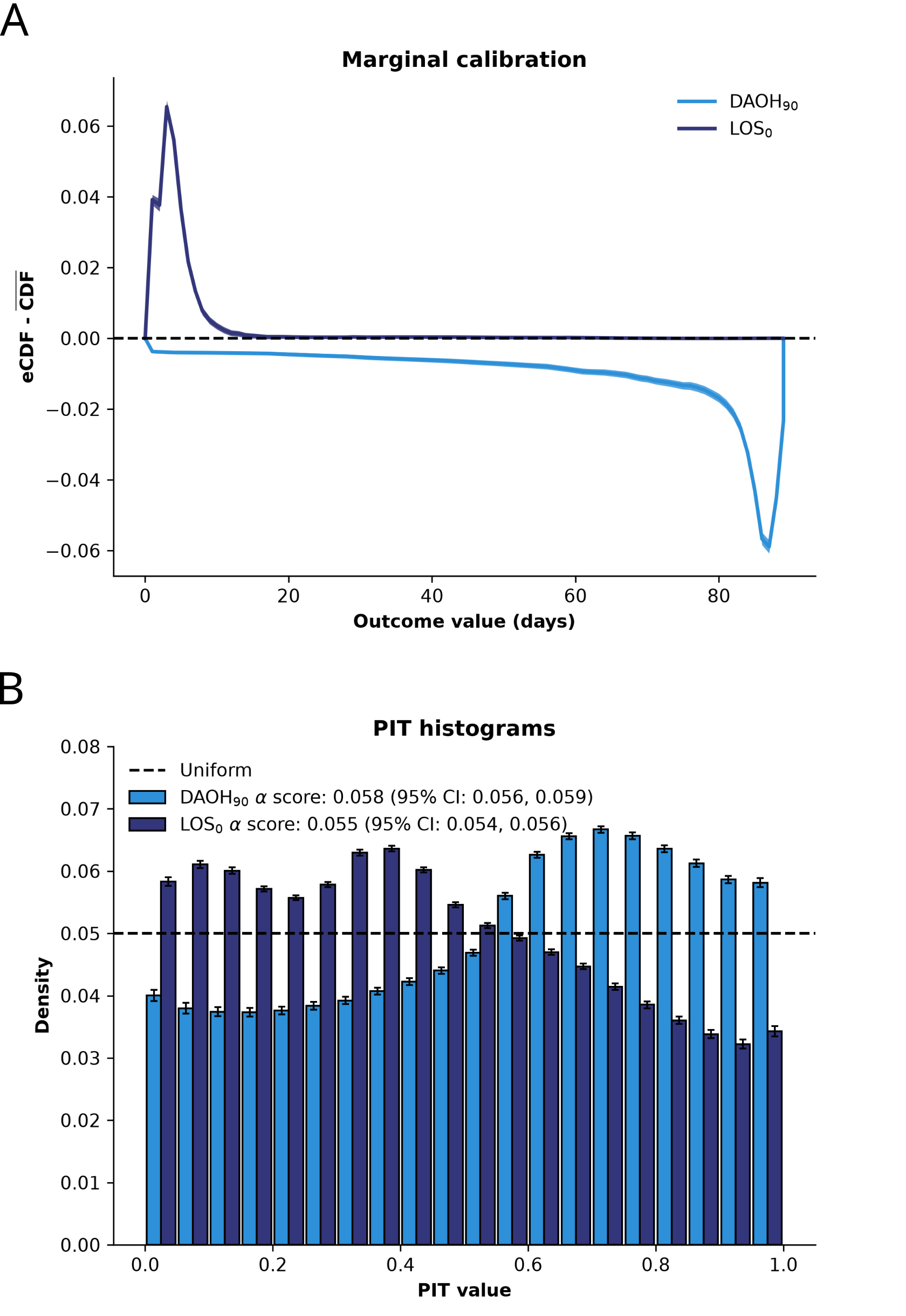

Figure 8: Calibration plots for the DAOH_90_ and LOS_0_ models. Panel A shows the marginal calibration curves with 95% CI as the shaded area. The LOS_0_ model displayed positive miscalibration, corresponding to overestimating the length of stay. On the contrary, the DAOH_90_ model displayed negative miscalibration near 85 days, thereby underestimating the DAOH_90_. These results are reflected in the PIT histograms (Panel B) which were skewed to the right for LOS_0_ and to the left for DAOH_90_. The α score measured the distance to the uniform distribution which corresponded to ideal calibration. The error bars represented the 95% CI.

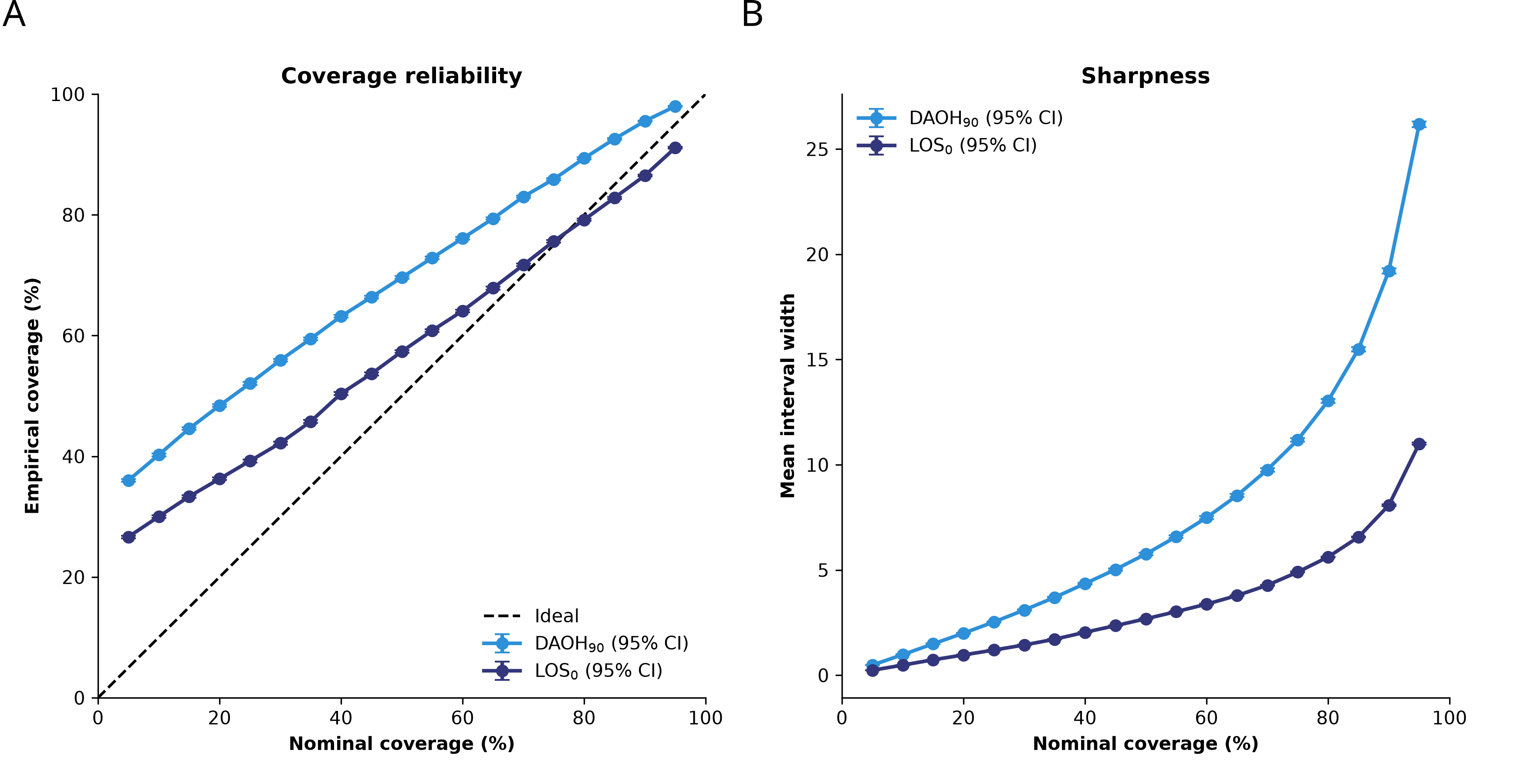
Figure 9: Prediction interval evaluation for both discrete outcome models. Panel A shows the coverage reliability, and evaluated the number of times the true value was present in the prediction intervals at different significance levels. At 95%, the DAOH_90_ model over-covered with 98% of values in the interval, whereas the LOS_0_ model under-covered with only 90%. Panel B displayed the mean interval width at different significance levels. On average, the 95% prediction intervals for the DAOH_90_ model were 26.2 days and 10.9 days for the LOS_0_ model.

**Supplementary Appendixes**

**Appendix A** **– Post-operative complication definitions**

*Table A1: Definitions of post-operative complications.*

| Complication | ACHI Codes | |
| --- | --- | --- |
| **Acute Kidney Injury** | Acute kidney failure with tubular necrosis | N170 |
|  | Acute kidney failure with acute cortical necrosis | N171 |
|  | Acute kidney failure with medullary necrosis | N172 |
|  | Other acute kidney failure | N178 |
|  | Acute kidney failure, unspecified | N179 |
|  | Anuria and oliguria | R34 |
|  | Postprocedural kidney failure | N990 |
|  | Hemodialysis | 1310000 |
|  | Intermittent hemofiltration | 1310001 |
|  | Continuous hemofiltration | 1310002 |
|  | Intermittent hemodiafiltration | 1310003 |
|  | Continuous hemodiafiltration | 1310004 |
| **Cardiac Arrhythmia** | Atrioventricular block, complete | I442 |
| **Patients with any of these codes documented in the 5 years prior to their index operation were excluded from this outcome* | Supraventricular tachycardia | I471 |
|  | Ventricular tachycardia | I472 |
|  | Paroxysmal tachycardia, unspecified | I479 |
|  | Atrial fibrillation and flutter | I48 |
|  | Cardiac arrhythmia, unspecified | I499 |
| **Delirium** | Somnolence | R400 |
|  | Stupor | R401 |
|  | Coma | R402 |
|  | Disorientation, unspecified | R410 |
|  | Anterograde amnesia | R411 |
|  | Retrograde amnesia | R412 |
|  | Other amnesia | R413 |
|  | Other and unspecified symptoms and signs involving cognitive functions and awareness | R418 |
|  | Auditory hallucinations | R440 |
|  | Visual hallucinations | R441 |
|  | Other hallucinations | R442 |
|  | Hallucinations, unspecified | R443 |
|  | Other and unspecified symptoms and signs involving general sensations and perceptions | R448 |
|  | Restlessness and agitation | R451 |
|  | Delirium not superimposed on dementia, so described | F050 |
|  | Delirium superimposed on dementia | F051 |
|  | Other delirium | F058 |
|  | Delirium, unspecified | F059 |
|  | Acute delirium | 2930 |
| **Gastrointestinal Bleeding** | Gastric ulcer, acute with haemorrhage | K250 |
|  | Gastric ulcer, acute with both haemorrhage and perforation | K252 |
|  | Gastric ulcer, chronic or unspecified with haemorrhage | K254 |
|  | Gastric ulcer, chronic or unspecified with both haemorrhage and perforation | K256 |
|  | Duodenal ulcer, acute with haemorrhage | K260 |
|  | Duodenal ulcer, acute with both haemorrhage and perforation | K262 |
|  | Duodenal ulcer, chronic or unspecified with haemorrhage | K264 |
|  | Duodenal ulcer, chronic or unspecified with both haemorrhage and perforation | K266 |
|  | Peptic ulcer, acute with haemorrhage | K270 |
|  | Peptic ulcer, acute with both haemorrhage and perforation | K272 |
|  | Peptic ulcer, chronic or unspecified with haemorrhage | K274 |
|  | Peptic ulcer, chronic or unspecified with both haemorrhage and perforation | K276 |
|  | Gastrojejunal ulcer, acute with haemorrhage | K280 |
|  | Gastrojejunal ulcer, acute with both haemorrhage and perforation | K282 |
|  | Gastrojejunal ulcer, chronic or unspecified with haemorrhage | K284 |
|  | Gastrojejunal ulcer, chronic or unspecified with both haemorrhage and perforation | K286 |
|  | Acute haemorrhagic gastritis | K290 |
|  | Alcoholic gastritis, with mention of haemorrhage | K2921 |
|  | Chronic superficial gastritis, with mention of haemorrhage | K2931 |
|  | Chronic atrophic gastritis, with mention of haemorrhage | K2941 |
|  | Chronic gastritis, unspecified, with mention of haemorrhage | K2951 |
|  | Other gastritis, with mention of haemorrhage | K2961 |
|  | Gastritis, unspecified, with mention of haemorrhage | K2971 |
|  | Duodenitis, with mention of haemorrhage | K2981 |
|  | Gastroduodenitis, unspecified, with mention of haemorrhage | K2991 |
|  | Angiodysplasia of stomach with haemorrhage | K3182 |
|  | Angiodysplasia of colon with haemorrhage | K5522 |
|  | Angiodysplasia of small intestine, with haemorrhage | K5532 |
|  | Diverticulosis of small intestine with haemorrhage, perforation and abscess | K5701 |
|  | Diverticulitis of small intestine with haemorrhage, perforation and abscess | K5703 |
|  | Diverticulosis of small intestine without perforation or abscess, with haemorrhage | K5711 |
|  | Diverticulitis of small intestine without perforation or abscess, with haemorrhage | K5713 |
|  | Diverticulosis of large intestine with haemorrhage, perforation and abscess | K5721 |
|  | Diverticulitis of large intestine with haemorrhage, perforation and abscess | K5723 |
|  | Diverticulosis of large intestine without perforation or abscess, with haemorrhage | K5731 |
|  | Diverticulitis of large intestine without perforation or abscess, with haemorrhage | K5733 |
|  | Diverticulosis of both small and large intestine with haemorrhage, perforation and abscess | K5741 |
|  | Diverticulitis of both small and large intestine with haemorrhage, perforation and abscess | K5743 |
|  | Diverticulosis of both small and large intestine without perforation or abscess, with haemorrhage | K5751 |
|  | Diverticulitis of both small and large intestine without perforation or abscess, with haemorrhage | K5753 |
|  | Diverticulosis of intestine, part unspecified, with haemorrhage, perforation and abscess | K5781 |
|  | Diverticulitis of intestine, part unspecified, with haemorrhage, perforation and abscess | K5783 |
|  | Diverticulosis of intestine, part unspecified, without perforation or abscess, with haemorrhage | K5791 |
|  | Diverticulitis of intestine, part unspecified, without perforation or abscess, with haemorrhage | K5793 |
|  | Haemorrhage from stoma of the digestive system | K9141 |
|  | Haematemesis | K920 |
|  | Melaena | K921 |
|  | Gastrointestinal haemorrhage, unspecified | K922 |
| **Haemorrhage** | Haemorrhage and haematoma complicating a procedure, not elsewhere classified | T810 |
|  | Acute posthaemorrhagic anaemia | D62 |
|  | Control postoperative haemorrhage NEC | 3005800 |
|  | Unintent cut perf haem during surg op | Y600 |
|  | Control of postoperative bleeding or thrombosis after intra-abdominal vascular procedure | 3384500 |
|  | Control of postoperative bleeding or thrombosis of an extremity after vascular procedure | 3384800 |
| **Implant / Graft Complication** | Infection and inflammatory reaction due to other cardiac and vascular devices, implants and grafts | T827 |
|  | Other specified complications of cardiac and vascular prosthetic devices, implants and grafts | T828 |
|  | Mechanical complication of gastrointestinal prosthetic devices, implants and grafts | T855 |
|  | Other complications of genitourinary prosthetic devices, implants and grafts | T838 |
|  | Other complications of genitourinary prosthetic devices, implants and grafts | T848 |
|  | Mechanical complication of other urinary devices and implants | T831 |
|  | Infection and inflammatory reaction due to other internal prosthetic devices, implants and grafts | T8578 |
|  | Infection and inflammatory reaction due to other internal prosthetic devices, implants and grafts | T8588 |
|  | Mechanical complication of other cardiac and vascular devices and implants | T825 |
|  | Infection and inflammatory reaction due to internal fixation device [any site] | T846 |
|  | Infection and inflammatory reaction due to other internal orthopaedic prosthetic devices, implants and grafts | T847 |
|  | Mechanical complication of other vascular grafts | T823 |
|  | Mechanical complication of gastrointestinal prosthetic devices, implants and grafts | T855 |
|  | Mechanical complication of urinary (indwelling) catheter | T830 |
| **Myocardial Event** | Cardiac arrest with successful resuscitation | I460 |
|  | Sudden cardiac death, so described | I461 |
|  | Cardiac arrest, unspecified | I469 |
|  | Ventricular fibrillation and flutter | I490 |
|  | Cardiopulmonary resuscitation | 9205200 |
|  | Acute transmural myocardial infarction of anterior wall | I210 |
|  | Acute transmural myocardial infarction of inferior wall | I211 |
|  | Acute transmural myocardial infarction of other sites | I212 |
|  | Acute transmural myocardial infarction of unspecified site | I213 |
|  | Acute subendocardial myocardial infarction | I214 |
|  | Acute myocardial infarction, unspecified | I219 |
|  | Subsequent myocardial infarction of anterior wall | I220 |
|  | Subsequent myocardial infarction of inferior wall | I221 |
|  | Subsequent myocardial infarction of other sites | I228 |
|  | Subsequent myocardial infarction of unspecified site | I229 |
| **Pneumonia** | Pneumonia due to Streptococcus pneumoniae | J13 |
|  | Pneumonia due to Haemophilus influenzae | J14 |
|  | Pneumonia due to Klebsiella pneumoniae | J150 |
|  | Pneumonia due to Pseudomonas | J151 |
|  | Pneumonia due to staphylococcus | J152 |
|  | Pneumonia due to streptococcus, group B | J153 |
|  | Pneumonia due to other streptococci | J154 |
|  | Pneumonia due to Escherichia coli | J155 |
|  | Pneumonia due to other Gram-negative bacteria | J156 |
|  | Other bacterial pneumonia | J158 |
|  | Bacterial pneumonia, unspecified | J159 |
|  | Pneumonia in bacterial diseases classified elsewhere | J170 |
|  | Bronchopneumonia, unspecified | J180 |
|  | Lobar pneumonia, unspecified | J182 |
|  | Other pneumonia, organism unspecified | J188 |
|  | Pneumonia, unspecified | J189 |
|  | Pneumonitis due to food and vomit | J690 |
|  | Pneumonitis due to other solids and liquids | J698 |
|  | Inhalation of gastric contents | W78 |
| **Respiratory Failure** | Acute respiratory failure | J960 |
|  | Acute respiratory failure, type I | J9600 |
|  | Acute respiratory failure, type II | J9601 |
|  | Acute respiratory failure, type unspecified | J9609 |
|  | Respiratory failure, unspecified | J969 |
|  | Respiratory failure, unspecified, type I | J9690 |
|  | Respiratory failure, unspecified, type II | J9691 |
|  | Respiratory failure, unspecified, type unspecified | J9699 |
|  | Adult respiratory distress syndrome | J80 |
|  | Respiratory arrest | R092 |
|  | Unspecified threat to breathing | W84 |
|  | Management of continuous ventilatory support, <= 24 hours | 1388200 |
|  | Management of continuous ventilatory support, > 24 hours and < 96 hours | 1388201 |
|  | Management of continuous ventilatory support, >= 96 hours | 1388202 |
|  | Management of noninvasive ventilatory support, <= 24 hours | 9220900 |
|  | Management of noninvasive ventilatory support, > 24 and < 96 hours | 9220901 |
|  | Management of noninvasive ventilatory support, >= 96 hours | 9220902 |
| **Sepsis** | Sepsis due to streptococcus, group A | A400 |
|  | Sepsis due to streptococcus, group B | A401 |
|  | Sepsis due to streptococcus, group D and enterococcus | A402 |
|  | Sepsis due to Streptococcus pneumoniae | A403 |
|  | Other streptococcal sepsis | A408 |
|  | Streptococcal sepsis, unspecified | A409 |
|  | Sepsis due to Staphylococcus aureus | A410 |
|  | Sepsis due to other specified staphylococcus | A411 |
|  | Sepsis due to unspecified staphylococcus | A412 |
|  | Sepsis due to Haemophilus influenzae | A413 |
|  | Sepsis due to anaerobes | A414 |
|  | Sepsis due to unspecified Gram-negative organisms | A4150 |
|  | Sepsis due to Escherichia coli [E. Coli] | A4151 |
|  | Sepsis due to Pseudomonas | A4152 |
|  | Sepsis due to other Gram-negative organisms | A4158 |
|  | Other specified sepsis | A418 |
|  | Sepsis, unspecified | A419 |
|  | Septic shock | R572 |
|  | Sepsis following a procedure | T8142 |
|  | Severe sepsis | R651 |
| **Shock** | Cardiogenic shock | R570 |
|  | Hypovolaemic shock | R571 |
|  | Other shock | R578 |
|  | Shock, unspecified | R579 |
|  | Anaphylaxis and anaphylactic shock due to adverse food reaction | T780 |
|  | Anaphylaxis and anaphylactic shock, unspecified | T782 |
|  | Anaphylaxis and anaphylactic shock due to serum | T805 |
|  | Shock during or resulting from a procedure, not elsewhere classified | T811 |
|  | Shock due to anaesthesia | T882 |
|  | br>Anaphylactic shock due to adverse effect of correct drug or medicament properly administered | T886 |
|  | Nonmechanical methods of resuscitation | 9204200 |
| **Surgical Site Infection** | Post traumatic wound infection, not elsewhere classified | T793 |
|  | Disruption of operation wound, not elsewhere classified | T813 |
|  | Wound infection following a procedure, not elsewhere classified | T814 |
|  | Wound infection following a procedure | T8141 |
| **Stroke** | Cerebral infarction due to thrombosis of precerebral arteries | I630 |
| **Patients with any of these codes documented in the 5 years prior to their index operation were excluded from this outcome* | Cerebral infarction due to embolism of precerebral arteries | I631 |
|  | Cerebral infarction due to unspecified occlusion or stenosis of precerebral arteries | I632 |
|  | Cerebral infarction due to thrombosis of cerebral arteries | I633 |
|  | Cerebral infarction due to embolism of cerebral arteries | I634 |
|  | Cerebral infarction due to unspecified occlusion or stenosis of cerebral arteries | I635 |
|  | Other cerebral infarction | I638 |
|  | Cerebral infarction, unspecified | I639 |
|  | Stroke, not specified as haemorrhage or infarction | I64 |
|  | Flaccid hemiplegia | G810 |
|  | Spastic hemiplegia | G811 |
|  | Hemiplegia, unspecified | G819 |
| **Urinary Track Infection** | Urinary tract infection site not spec | N390 |
|  | Infectn inf dt prosth dev impl urin sys | T835 |
|  | Pyonephrosis | N136 |
| **Venous Thromboembolism** | Pulmonary embolism with mention of acute cor pulmonale | I260 |
|  | Pulmonary embolism without mention of acute cor pulmonale | I269 |
|  | Phlebitis and thrombophlebitis of femoral vein | I801 |
|  | Phlebitis and thrombophlebitis of other deep vessels of lower extremities | I802 |
|  | Phlebitis and thrombophlebitis of deep vessels of lower extremities, not elsewhere classified | I8020 |
|  | Phlebitis and thrombophlebitis of iliac vein | I8021 |
|  | Phlebitis and thrombophlebitis of popliteal vein | I8022 |
|  | br>Phlebitis and thrombophlebitis of lower extremities, unspecified | I803 |
|  | Phlebitis and thrombophlebitis of unspecified site | I809 |
|  | Embolism and thrombosis of other specified veins | I828 |

**Appendix B** **– Data characteristics**

Table B1: Patient characteristics for each data set.

| **Features** | **Train (2010–2022)**  N = 2,239,441 | **Recalibration (2023)**  N = 177,395 | **Test (2024)**  N = 168,750 |
| --- | --- | --- | --- |
| **Age**, median (IQR) | 48.0 (32.0–65.0) | 50.0 (33.0–67.0) | 51.0 (34.0–68.0) |
| **Sex at birth** | | |  |
| F | 1,309,873 (58.5%) | 104,172 (58.7%) | 103,145 (61.1%) |
| M | 929,552 (41.5%) | 73,203 (41.3%) | 65,580 (38.9%) |
| Missing | 16 (0.0%) | 20 (0.0%) | 25 (0.0%) |
| **Ethnicity** | | |  |
| European | 1,577,936 (70.5%) | 114,825 (64.7%) | 105,090 (62.3%) |
| Asian | 180,924 (8.1%) | 18,948 (10.7%) | 20,597 (12.2%) |
| Pacific Peoples | 136,394 (6.1%) | 11,992 (6.8%) | 11,749 (7.0%) |
| Māori | 307,575 (13.7%) | 27,930 (15.7%) | 27,620 (16.4%) |
| MELAA/Other | 34,235 (1.5%) | 3,479 (2.0%) | 3,442 (2.0%) |
| Missing | 2,377 (0.1%) | 221 (0.1%) | 252 (0.1%) |
| **Admission source** | | |  |
| Routine | 2,190,134 (97.8%) | 173,666 (97.9%) | 164,776 (97.6%) |
| Transfer | 49,307 (2.2%) | 3,729 (2.1%) | 3,974 (2.4%) |
| **Admission acuity** | | |  |
| Acute | 603,225 (26.9%) | 51,616 (29.1%) | 53,809 (31.9%) |
| Elective | 1,636,216 (73.1%) | 125,779 (70.9%) | 114,941 (68.1%) |
| **Trauma** | | |  |
| False | 2,018,562 (90.1%) | 159,654 (90.0%) | 152,104 (90.1%) |
| True | 220,879 (9.9%) | 17,741 (10.0%) | 16,646 (9.9%) |
| **Prior cancer** | | |  |
| False | 1,854,666 (82.8%) | 142,073 (80.1%) | 133,432 (79.1%) |
| True | 384,775 (17.2%) | 35,322 (19.9%) | 35,318 (20.9%) |
| **ASA score** | | |  |
| 1.0 | 521,042 (23.3%) | 26,711 (15.1%) | 26,352 (15.6%) |
| 2.0 | 832,621 (37.2%) | 75,276 (42.4%) | 80,740 (47.8%) |
| 3.0 | 342,813 (15.3%) | 35,364 (19.9%) | 38,673 (22.9%) |
| 4.0 | 54,880 (2.5%) | 5,142 (2.9%) | 5,109 (3.0%) |
| 5.0 | 1,866 (0.1%) | 191 (0.1%) | 197 (0.1%) |
| Missing | 486,219 (21.7%) | 34,711 (19.6%) | 17,679 (10.5%) |
| **Operation severity** | | |  |
| 1 | 122,089 (5.5%) | 9,940 (5.6%) | 8,294 (4.9%) |
| 2 | 1,034,729 (46.2%) | 75,963 (42.8%) | 70,094 (41.5%) |
| 3 | 841,013 (37.6%) | 71,799 (40.5%) | 70,571 (41.8%) |
| 4 | 173,818 (7.8%) | 14,247 (8.0%) | 14,329 (8.5%) |
| 5 | 67,792 (3.0%) | 5,446 (3.1%) | 5,462 (3.2%) |
| **Specialty** | | |  |
| Cardiac | 34,918 (1.6%) | 2,588 (1.5%) | 2,673 (1.6%) |
| ENT | 110,822 (4.9%) | 8,495 (4.8%) | 7,867 (4.7%) |
| General Surgery | 473,207 (21.1%) | 39,605 (22.3%) | 41,071 (24.3%) |
| Neurosurgery | 28,062 (1.3%) | 2,416 (1.4%) | 2,363 (1.4%) |
| Obstetrics & Gynaecology | 523,230 (23.4%) | 40,621 (22.9%) | 42,851 (25.4%) |
| Ophthalmology | 29,902 (1.3%) | 2,309 (1.3%) | 2,320 (1.4%) |
| Oral & Maxillofacial | 14,896 (0.7%) | 1,027 (0.6%) | 1,065 (0.6%) |
| Orthopaedics | 598,998 (26.7%) | 46,002 (25.9%) | 34,776 (20.6%) |
| Other | 461 (0.0%) | 54 (0.0%) | 47 (0.0%) |
| Plastics | 243,167 (10.9%) | 18,470 (10.4%) | 17,530 (10.4%) |
| Thoracic | 13,015 (0.6%) | 1,213 (0.7%) | 1,207 (0.7%) |
| Transplant | 3,617 (0.2%) | 321 (0.2%) | 346 (0.2%) |
| Urology | 128,868 (5.8%) | 11,637 (6.6%) | 11,750 (7.0%) |
| Vascular | 36,278 (1.6%) | 2,637 (1.5%) | 2,884 (1.7%) |
| **Sub-specialty** | | |  |
| Amputations | 7,559 (0.3%) | 709 (0.4%) | 629 (0.4%) |
| Aortic | 6,963 (0.3%) | 511 (0.3%) | 569 (0.3%) |
| Aortic Root / Ascending Aorta | 2,477 (0.1%) | 227 (0.1%) | 273 (0.2%) |
| Arthroscopy | 124,054 (5.5%) | 7,611 (4.3%) | 1,954 (1.2%) |
| Bladder | 28,485 (1.3%) | 2,555 (1.4%) | 2,470 (1.5%) |
| Breast | 49,659 (2.2%) | 4,145 (2.3%) | 4,194 (2.5%) |
| Burns | 3,312 (0.1%) | 271 (0.2%) | 253 (0.1%) |
| Carotid | 4,039 (0.2%) | 273 (0.2%) | 291 (0.2%) |
| Cervical & Vulval | 26,872 (1.2%) | 1,740 (1.0%) | 2,093 (1.2%) |
| Colorectal | 177,978 (7.9%) | 14,896 (8.4%) | 15,300 (9.1%) |
| Coronary Artery Bypass (CABG) | 18,117 (0.8%) | 1,287 (0.7%) | 1,300 (0.8%) |
| Cranial | 25,709 (1.1%) | 2,207 (1.2%) | 2,157 (1.3%) |
| Ear Surgery | 18,559 (0.8%) | 1,516 (0.9%) | 1,481 (0.9%) |
| Endocrine | 15,936 (0.7%) | 1,316 (0.7%) | 1,368 (0.8%) |
| Flaps & Reconstructions | 13,620 (0.6%) | 1,007 (0.6%) | 1,055 (0.6%) |
| Fracture / Trauma Fixation | 144,099 (6.4%) | 12,896 (7.3%) | 12,361 (7.3%) |
| HPB | 78,565 (3.5%) | 7,693 (4.3%) | 8,220 (4.9%) |
| Hand Surgery | 66,808 (3.0%) | 4,871 (2.7%) | 4,163 (2.5%) |
| Head & Neck Tumour / Resection | 7,881 (0.4%) | 653 (0.4%) | 698 (0.4%) |
| Heart | 156 (0.0%) | 14 (0.0%) | 14 (0.0%) |
| Hernia/Abdominal Wall | 80,977 (3.6%) | 6,421 (3.6%) | 6,572 (3.9%) |
| Hysterectomy & Uterus | 152,780 (6.8%) | 10,959 (6.2%) | 11,323 (6.7%) |
| Joint Replacement | 151,152 (6.7%) | 12,922 (7.3%) | 12,468 (7.4%) |
| Kidney | 11,988 (0.5%) | 1,346 (0.8%) | 1,402 (0.8%) |
| Liver | 450 (0.0%) | 43 (0.0%) | 44 (0.0%) |
| Lung | 237 (0.0%) | 22 (0.0%) | 28 (0.0%) |
| Lung Resection | 5,722 (0.3%) | 634 (0.4%) | 597 (0.4%) |
| Mediastinal | 624 (0.0%) | 41 (0.0%) | 46 (0.0%) |
| Mesenteric / Visceral | 215 (0.0%) | 14 (0.0%) | 20 (0.0%) |
| Miscellaneous Abdominal / Peritoneal | 54,356 (2.4%) | 3,839 (2.2%) | 3,945 (2.3%) |
| Nasal / Sinus Surgery | 42,161 (1.9%) | 3,168 (1.8%) | 2,451 (1.5%) |
| Obstetrics | 281,411 (12.6%) | 23,962 (13.5%) | 25,703 (15.2%) |
| Opthalmology | 29,902 (1.3%) | 2,309 (1.3%) | 2,320 (1.4%) |
| Oral & Maxillofacial | 14,896 (0.7%) | 1,027 (0.6%) | 1,065 (0.6%) |
| Other | 461 (0.0%) | 54 (0.0%) | 47 (0.0%) |
| Other Cardiac | 1,382 (0.1%) | 134 (0.1%) | 129 (0.1%) |
| Other ENT | 13,013 (0.6%) | 1,051 (0.6%) | 1,013 (0.6%) |
| Other Gynaecology | 12,836 (0.6%) | 1,043 (0.6%) | 973 (0.6%) |
| Other Neurosurgery | 150 (0.0%) | 13 (0.0%) | 15 (0.0%) |
| Other Orthopaedics | 120,064 (5.4%) | 8,065 (4.5%) | 4,501 (2.7%) |
| Other Soft Tissue | 148,753 (6.6%) | 11,569 (6.5%) | 11,345 (6.7%) |
| Other Thoracic | 3,037 (0.1%) | 266 (0.1%) | 286 (0.2%) |
| Other Urology | 1,309 (0.1%) | 77 (0.0%) | 36 (0.0%) |
| Other Vascular | 3,171 (0.1%) | 565 (0.3%) | 686 (0.4%) |
| Ovarian & Adnexal | 31,238 (1.4%) | 2,162 (1.2%) | 2,106 (1.2%) |
| Pelvic Floor & Prolapse | 18,093 (0.8%) | 755 (0.4%) | 653 (0.4%) |
| Peripheral Arterial | 15,383 (0.7%) | 1,046 (0.6%) | 1,070 (0.6%) |
| Peripheral Nerve | 238 (0.0%) | 16 (0.0%) | 11 (0.0%) |
| Pleural Procedures | 3,632 (0.2%) | 272 (0.2%) | 278 (0.2%) |
| Prostate | 31,896 (1.4%) | 2,694 (1.5%) | 2,817 (1.7%) |
| Scar Revision & Cosmetic | 10,674 (0.5%) | 752 (0.4%) | 714 (0.4%) |
| Spine | 54,035 (2.4%) | 3,979 (2.2%) | 3,043 (1.8%) |
| Testis / Scrotum / Penis | 23,487 (1.0%) | 1,756 (1.0%) | 1,656 (1.0%) |
| Throat / Larynx / Airway | 29,208 (1.3%) | 2,107 (1.2%) | 2,224 (1.3%) |
| Upper GI | 15,739 (0.7%) | 1,295 (0.7%) | 1,473 (0.9%) |
| Ureter | 34,474 (1.5%) | 3,451 (1.9%) | 3,628 (2.1%) |
| Valve Surgery | 12,942 (0.6%) | 940 (0.5%) | 971 (0.6%) |
| Venous | 6,507 (0.3%) | 228 (0.1%) | 248 (0.1%) |

Table B2: Predicted binary outcomes and their prevalence in the three sets.

| **Outcome** | **Train set** | **Recalibration set** | **Test set** |
| --- | --- | --- | --- |
|  | **(2010 – 2022)** | **(2023)** | **(2024)** |
|  | **N = 2,239,441** | **N = 177,395** | **N = 168,750** |
| **30-day mortality** | 15,056 (0.7%) | 1,201 (0.7%) | 1,247 (0.7%) |
| **90-day mortality** | 27,383 (1.2%) | 2,286 (1.3%) | 2,294 (1.4%) |
| **1-year mortality** | 64,336 (2.9%) | 5,271 (3.0%) | 4,873 (2.9%) |
| **30-day acute readmission** | 172,595 (7.7%) | 14,678 (8.3%) | 15,323 (9.1%) |
| **90-day acute readmission** | 268,770 (12.0%) | 22,889 (12.9%) | 23,601 (14.0%) |
| **Reoperation** | 83,162 (3.7%) | 7,125 (4.0%) | 7,126 (4.2%) |
| **Any complications** | 383,125 (17.1%) | 33,734 (19.0%) | 34,438 (20.4%) |
| **AKI** | 65,616 (2.9%) | 7,182 (4.0%) | 7,613 (4.5%) |
| **Cardiac arrhythmia** | 45,446 (2.0%) | 3,673 (2.1%) | 3,830 (2.3%) |
| **Delirium** | 54,367 (2.4%) | 5,133 (2.9%) | 5,284 (3.1%) |
| **GI bleeding** | 14,207 (0.6%) | 1,288 (0.7%) | 1,308 (0.8%) |
| **Haemorrhage** | 84,561 (3.8%) | 7,776 (4.4%) | 8,093 (4.8%) |
| **Implant / graft complications** | 51,364 (2.3%) | 4,871 (2.7%) | 4,981 (3.0%) |
| **Myocardial event** | 22,024 (1.0%) | 1,622 (0.9%) | 1,634 (1.0%) |
| **Pneumonia** | 37,028 (1.7%) | 3,510 (2.0%) | 3,638 (2.2%) |
| **Respiratory failure** | 28,691 (1.3%) | 2,332 (1.3%) | 2,334 (1.4%) |
| **Sepsis** | 29,357 (1.3%) | 3,171 (1.8%) | 2,845 (1.7%) |
| **Shock** | 4,646 (0.2%) | 616 (0.3%) | 690 (0.4%) |
| **SSI** | 62,778 (2.8%) | 4,631 (2.6%) | 4,720 (2.8%) |
| **Stroke** | 10,969 (0.5%) | 1,025 (0.6%) | 1,135 (0.7%) |
| **UTI** | 60,049 (2.7%) | 4,972 (2.8%) | 4,919 (2.9%) |
| **VTE** | 14,770 (0.7%) | 1,345 (0.8%) | 1,403 (0.8%) |

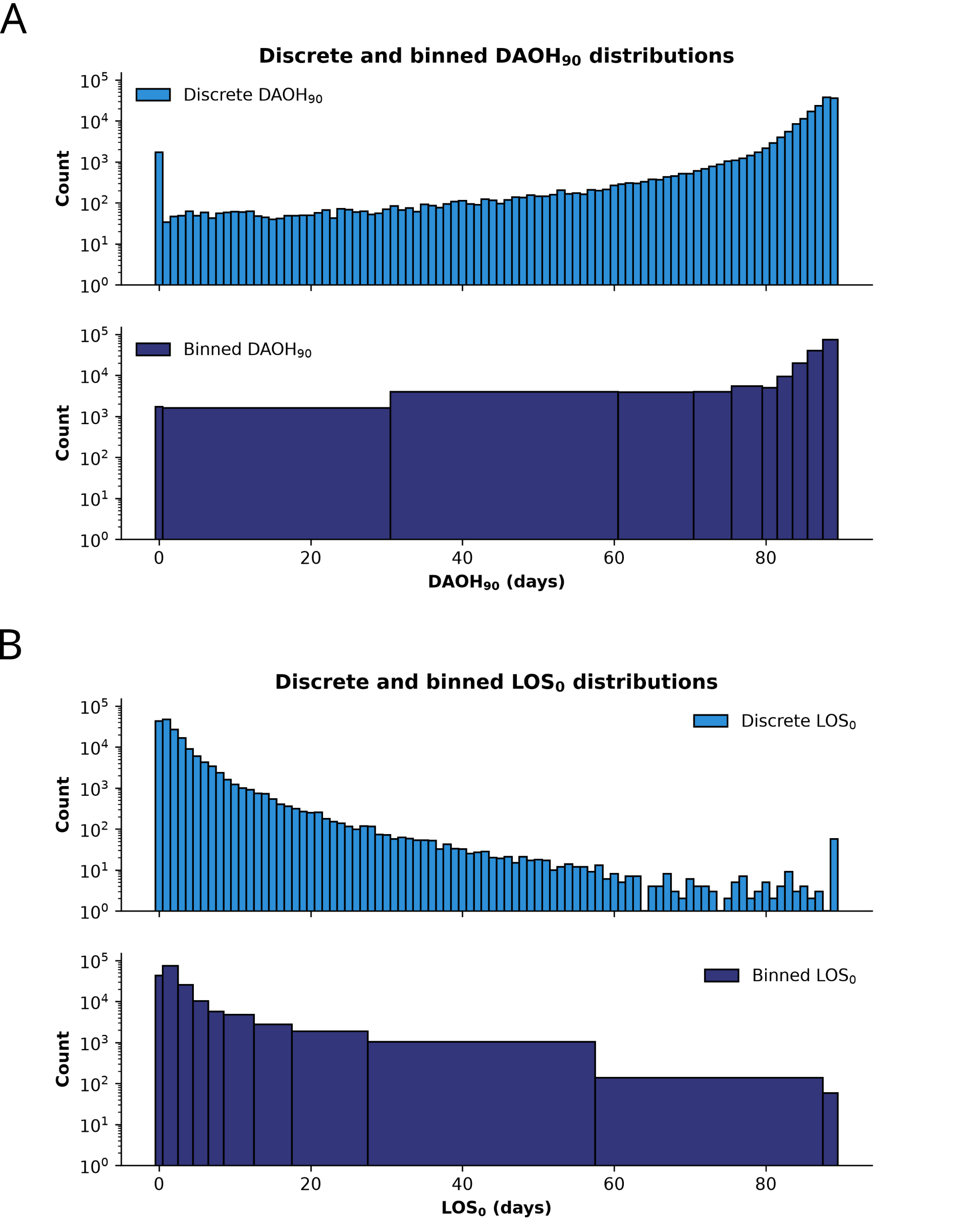
Figure B1: Discrete outcome test data distributions before and after the binning process. Panel A shows the DAOH_90_ data and Panel B the LOS_0_ data capped at 90 days.

**Appendix C** **– Cross-validation training results**

*Table C1: Training results from the 10-fold cross-validation for the binary outcomes.*

| **Outcome** | **AUROC** | **ICI (%)** |
| --- | --- | --- |
|  | mean ± std | mean ± std |
| **30-day mortality** | 0.96 ± 0.00 | 0.06 ± 0.01 |
| **90-day mortality** | 0.95 ± 0.00 | 0.11 ± 0.02 |
| **1-year mortality** | 0.93 ± 0.00 | 0.27 ± 0.02 |
| **30-day acute readmission** | 0.70 ± 0.00 | 0.30 ± 0.05 |
| **90-day acute readmission** | 0.71 ± 0.00 | 0.46 ± 0.06 |
| **Reoperation** | 0.80 ± 0.00 | 0.23 ± 0.03 |
| **Any complications** | 0.83 ± 0.00 | 1.00 ± 0.08 |
| **AKI** | 0.91 ± 0.00 | 0.26 ± 0.03 |
| **Cardiac arrhythmia** | 0.90 ± 0.00 | 0.15 ± 0.03 |
| **Delirium** | 0.91 ± 0.00 | 0.19 ± 0.03 |
| **GI bleeding** | 0.85 ± 0.00 | 0.02 ± 0.01 |
| **Haemorrhage** | 0.78 ± 0.00 | 0.26 ± 0.04 |
| **Implant / graft complications** | 0.83 ± 0.00 | 0.18 ± 0.02 |
| **Myocardial event** | 0.94 ± 0.00 | 0.07 ± 0.01 |
| **Pneumonia** | 0.90 ± 0.00 | 0.13 ± 0.02 |
| **Respiratory failure** | 0.93 ± 0.00 | 0.11 ± 0.03 |
| **Sepsis** | 0.88 ± 0.00 | 0.10 ± 0.02 |
| **Shock** | 0.84 ± 0.01 | 0.01 ± 0.01 |
| **SSI** | 0.82 ± 0.00 | 0.22 ± 0.03 |
| **Stroke** | 0.93 ± 0.00 | 0.03 ± 0.01 |
| **UTI** | 0.89 ± 0.00 | 0.23 ± 0.02 |
| **VTE** | 0.84 ± 0.00 | 0.03 ± 0.01 |

Table C2: Training results from the 10-fold cross-validation for the discrete outcomes.

| **Outcome** | **CRPS (days)** | **MAE (days)** | **MCA (days)** | **PIT α** |
| --- | --- | --- | --- | --- |
|  | mean ± std | mean ± std | mean ± std | mean ± std |
| **DAOH90** | 2.80 ± 0.01 | 3.72 ± 0.02 | 0.03 ± 0.01 | 0.02 ± 0.00 |
| **LOS0** | 1.16 ± 0.01 | 1.54 ± 0.01 | 0.01 ± 0.00 | 0.02 ± 0.00 |

**Appendix D** **– Geographic validation**

*Table D1: Results from the LOSO validation for the binary outcomes.*

| **Outcome** | **AUROC** | **ICI (%)** |
| --- | --- | --- |
|  | mean ± std | mean ± std |
| **30-day mortality** | 0.95 ± 0.01 | 0.09 ± 0.05 |
| **90-day mortality** | 0.95 ± 0.01 | 0.17 ± 0.06 |
| **1-year mortality** | 0.93 ± 0.01 | 0.36 ± 0.12 |
| **30-day acute readmission** | 0.70 ± 0.01 | 0.65 ± 0.32 |
| **90-day acute readmission** | 0.71 ± 0.01 | 0.92 ± 0.46 |
| **Reoperation** | 0.80 ± 0.01 | 0.35 ± 0.15 |
| **Any complications** | 0.82 ± 0.01 | 1.35 ± 0.61 |
| **AKI** | 0.91 ± 0.01 | 0.46 ± 0.20 |
| **Cardiac arrhythmia** | 0.89 ± 0.01 | 0.21 ± 0.10 |
| **Delirium** | 0.91 ± 0.01 | 0.42 ± 0.20 |
| **GI bleeding** | 0.84 ± 0.02 | 0.09 ± 0.06 |
| **Haemorrhage** | 0.78 ± 0.01 | 0.65 ± 0.39 |
| **Implant / graft complications** | 0.83 ± 0.01 | 0.36 ± 0.20 |
| **Myocardial event** | 0.94 ± 0.01 | 0.14 ± 0.04 |
| **Pneumonia** | 0.89 ± 0.01 | 0.22 ± 0.11 |
| **Respiratory failure** | 0.93 ± 0.01 | 0.21 ± 0.16 |
| **Sepsis** | 0.88 ± 0.01 | 0.24 ± 0.18 |
| **Shock** | 0.84 ± 0.02 | 0.04 ± 0.02 |
| **SSI** | 0.81 ± 0.01 | 0.31 ± 0.13 |
| **Stroke** | 0.92 ± 0.02 | 0.06 ± 0.02 |
| **UTI** | 0.89 ± 0.01 | 0.44 ± 0.22 |
| **VTE** | 0.83 ± 0.02 | 0.10 ± 0.05 |

Table D2: Results from the LOSO validation for the discrete outcomes.

| **Outcome** | **CRPS (days)** | **MAE (days)** | **MCA (days)** | **PIT α** |
| --- | --- | --- | --- | --- |
|  | mean ± std | mean ± std | mean ± std | mean ± std |
| **DAOH90** | 2.83 ± 0.33 | 3.75 ± 0.44 | 0.27 ± 0.22 | 0.02 ± 0.01 |
| **LOS0** | 1.15 ± 0.13 | 1.53 ± 0.16 | 0.18 ± 0.07 | 0.02 ± 0.01 |

**Appendix E** **– Sensitivity analysis results**

Table E1: Sensitivity analysis results on the test set for the binary outcomes. The missing values were removed from the data and the same parameters were used to train and evaluate the models.

| **Outcome** | **AUROC** | **ICI (%)** |
| --- | --- | --- |
|  | mean (95% CI) | mean (95% CI) |
| **30-day mortality** | 0.95 (0.94 – 0.95) | 0.09 (0.06 – 0.14) |
| **90-day mortality** | 0.94 (0.94 – 0.95) | 0.16 (0.12 – 0.21) |
| **1-year mortality** | 0.92 (0.92 – 0.93) | 0.29 (0.22 – 0.36) |
| **30-day acute readmission** | 0.68 (0.68 – 0.69) | 0.30 (0.21 – 0.44) |
| **90-day acute readmission** | 0.69 (0.68 – 0.69) | 0.33 (0.22 – 0.47) |
| **Reoperation** | 0.80 (0.79 – 0.80) | 0.26 (0.19 – 0.35) |
| **Any complications** | 0.80 (0.80 – 0.81) | 0.19 (0.13 – 0.36) |
| **AKI** | 0.88 (0.88 – 0.89) | 0.24 (0.11 – 0.31) |
| **Cardiac arrhythmia** | 0.88 (0.87 – 0.88) | 0.21 (0.16 – 0.28) |
| **Delirium** | 0.91 (0.90 – 0.91) | 0.09 (0.04 – 0.17) |
| **GI bleeding** | 0.84 (0.83 – 0.85) | 0.04 (0.01 – 0.07) |
| **Haemorrhage** | 0.74 (0.74 – 0.75) | 0.06 (0.03 – 0.20) |
| **Implant / graft complications** | 0.82 (0.81 – 0.82) | 0.29 (0.24 – 0.37) |
| **Myocardial event** | 0.93 (0.92 – 0.94) | 0.15 (0.12 – 0.19) |
| **Pneumonia** | 0.89 (0.88 – 0.89) | 0.25 (0.18 – 0.31) |
| **Respiratory failure** | 0.93 (0.93 – 0.94) | 0.07 (0.02 – 0.12) |
| **Sepsis** | 0.86 (0.86 – 0.87) | 0.28 (0.22 – 0.34) |
| **Shock** | 0.84 (0.82 – 0.86) | 0.04 (0.01 – 0.07) |
| **SSI** | 0.81 (0.81 – 0.82) | 0.40 (0.32 – 0.48) |
| **Stroke** | 0.94 (0.93 – 0.95) | 0.02 (0.02 – 0.07) |
| **UTI** | 0.88 (0.88 – 0.89) | 0.15 (0.08 – 0.23) |
| **VTE** | 0.83 (0.82 – 0.84) | 0.02 (0.01 – 0.07) |

*Table E2: Sensitivity analysis results on the test set for the discrete outcomes. The missing values were removed from the data and the same parameters were used to train and evaluate the models.*

| **Outcome** | **CRPS (days)** | **MAE (days)** | **MCA (days)** | **PIT α** |
| --- | --- | --- | --- | --- |
|  | mean (95% CI) | mean (95% CI) | mean (95% CI) | mean (95% CI) |
| **DAOH90** | 3.01 (2.97 – 3.04) | 3.97 (3.92 – 4.02) | 0.86 (0.81 – 0.91) | 0.06 (0.06 – 0.06) |
| **LOS0** | 1.37 (1.35 – 1.38) | 1.83 (1.81 – 1.85) | 0.32 (0.30 – 0.34) | 0.06 (0.06 – 0.06) |
